# Recalibrate, update or build: how a hospital that receives a prediction model should decide. A study in four ICU databases with two pre-registered confirmatory phases

**DOI:** 10.64898/2026.12.21.26368452

**Authors:** Rosalía Cayuela, Clara Brunet, Petter Peñafiel, Ramsés Marrero García

## Abstract

**Objective:** A hospital that receives a prediction model developed elsewhere can adopt and recalibrate it, update it with its own data, or build its own. The external model is known to be a good starting point, but not how the hospital should decide with its own sample. We studied which procedure it can use to choose, whether the usual dataset-shift diagnostics indicate when to build, how much each option gains, and whether the answers hold in single hospitals, over time and when the inputs are poorly harmonized.

**Materials and methods:** Four public ICU databases from Korea and the United States (INSPIRE, MIMIC-IV, eICU-CRD and NWICU) and four outcomes: hypotension in the next 6 h, post-ICU length of stay and death (T2), vasopressor initiation in the next 6 h, and ICU discharge within 24 h. A LightGBM developed in other systems was transported to each target. With 100 to 4,000 local patients (8,000 in T2), in repeated samples, we compared adopting it (logistic recalibration), updating it (boosting that starts from its logit) and building an own model, with tuned variants, and four ways of choosing from the local sample. Hypotension and T2 are exploratory. The first confirmatory phase (OSF 10.17605/OSF.IO/YPBVH) used two new outcomes in 9 units. The second (OSF 10.17605/OSF.IO/SAJEX) used 15 single eICU-CRD hospitals, a temporal split of MIMIC-IV and four levels of input-harmonization error, with balanced options. Operational readings, deviations and sensitivity analyses were dated in a decision log before being run.

**Results:** Choosing by cross-validation in the local sample had the lowest regret: with 1,000 or more patients, a median of 0.0007 nats in the first phase (closed testing, 0.0026; fixed rules, 0.0068 and 0.0087) and 0.0001 in the second (G4, a less demanding criterion than H2, which was not met). The shift diagnostic separated own-model wins when all scenarios were pooled (risk difference 0.37; 95 % CI 0.23 to 0.51; G2), but not without induced harmonization errors (0.10; −0.01 to 0.20). A unit error in the external model’s inputs raised the share of samples in which the own model won from 24 % to 81 % (G3). With balanced options, building beat updating in 4 of 17 units: two with a relation shift and two by 0.002 nats or less. In 30 single-hospital units with up to 500 patients, building did not beat updating (G1).

**Conclusion:** For a hospital that receives an external model, two pre-registered phases support a procedure: check that the model receives its inputs as it expects them, recalibrate it with a few hundred patients, update it with more, and choose among the options by cross-validation in the local sample. Building an own model clearly beat starting from the external model only when the relation between predictors and outcome changed, and the usual shift diagnostics were not enough to anticipate it.

**What was known:** A model developed in other centres is usually a better starting point than an own model when the hospital has few patients, and recalibration corrects much of its transport failure. It was not known how the hospital should choose with its own sample, or whether shift diagnostics help it do so.

**What this study adds:** In two pre-registered phases across four ICU databases, choosing by cross-validation in the local sample outperformed closed testing and fixed rules; the usual shift diagnostics did not indicate when to build an own model except with poorly harmonized inputs; and a harmonization error weighed more than any other difference.

**What it implies:** Check the inputs, recalibrate, update and choose by cross-validation, rather than deciding by sample-size thresholds or shift diagnostics.

## 1. Introduction

Hospitals increasingly receive prediction models developed in other centres. When it changes hospital, a model performs worse, above all in calibration, while the ranking of patients is better preserved (Davis et al., 2017; Yao et al., 2026); hence the recommendation to validate it in the centre that will use it and to repeat that validation (Sperrin et al., 2022; Youssef et al., 2023).

After validation, the hospital can adopt the model and recalibrate it, update it by re-estimating part or all of it, or build its own. For regression models there is an updating hierarchy (Janssen et al., 2008; Binuya et al., 2022), a closed testing procedure to choose the step (Vergouwe et al., 2017) and sample-size rules for development and validation (Riley et al., 2020, 2021). For machine learning the guidance is scarce: multicentre ICU studies show that a local model needs thousands of patients to match an external one (Johnson et al., 2018; Bohlen et al., 2026) and that retraining a source model usually beats training from scratch (Tranchellini et al., 2026). Adaptation without retraining, such as PRAM (Jeong et al., 2026), is analysed in a separate paper (Cayuela et al., 2026).

What is missing is how the hospital should decide with its own sample. The framework of Debray et al. (2015) suggests that it depends on the type of shift: if the target differs mainly in the level of risk, correcting or refining the external model is enough; if the relation between predictors and outcome changes, an own model could pay off early. It is not known whether a few hundred patients allow the two situations to be told apart, nor whether the answer holds in a single centre, over time, or when the model receives data with other units, definitions or coding, as often happens at deployment.

This study does not aim to show that the external model is usually enough, but how the hospital should decide and whether the tools proposed for that purpose work, in a design with an exploratory phase, two pre-registered confirmatory phases and sensitivity analyses specified before being run. There are four questions:

1. Which procedure the hospital can use to choose between adopting, updating and building using only its own sample: cross-validation, closed testing or a fixed rule.
2. Whether the type of shift between centres, measured with a few hundred patients, indicates when building an own model pays off.
3. How much is gained by updating or building compared with starting from the external model, with the number of patients a hospital has and in new outcomes.
4. Whether the answers hold in single hospitals, over time and when the external model receives poorly harmonized inputs.

## 2. Methods

The study follows TRIPOD+AI (Collins et al., 2024). It is a retrospective transportability study across four public ICU databases, with an exploratory phase and two pre-registered confirmatory phases.

### Status of the analyses

The exploratory phase (hypotension and T2) was specified in writing in the repository’s decision log before being run, between 15 and 17 November 2026, but after the transport results for those two outcomes were known; the thresholds of the diagnostic rule were set knowing those results. To test them, the first confirmatory phase was pre-registered on OSF (10.17605/OSF.IO/YPBVH) before any model was fitted for its two new outcomes. After an internal review, the second confirmatory phase was pre-registered (OSF 10.17605/OSF.IO/SAJEX) before any model was fitted for its analyses; only patients and prevalences had been counted.

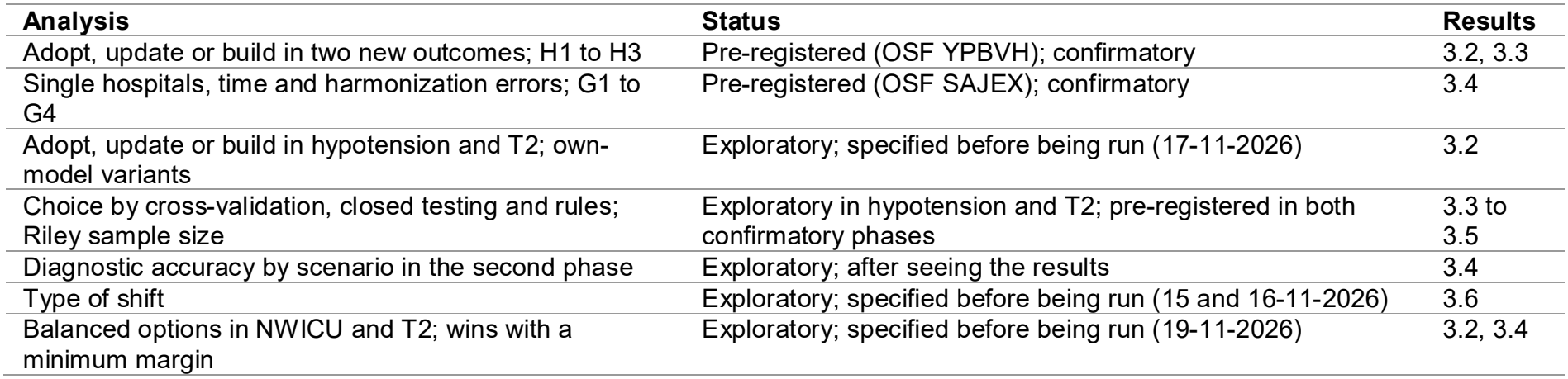

| **Analysis** | **Status** | **Results** |
|---|---|---|
| Adopt, update or build in two new outcomes; H1 to H3 | Pre-registered (OSF YPBVH); confirmatory | 3.2, 3.3 |
| Single hospitals, time and harmonization errors; G1 to G4 | Pre-registered (OSF SAJEX); confirmatory | 3.4 |
| Adopt, update or build in hypotension and T2; own-model variants | Exploratory; specified before being run (17-11-2026) | 3.2 |
| Choice by cross-validation, closed testing and rules; Riley sample size | Exploratory in hypotension and T2; pre-registered in both confirmatory phases | 3.3 to 3.5 |
| Diagnostic accuracy by scenario in the second phase | Exploratory; after seeing the results | 3.4 |
| Type of shift | Exploratory; specified before being run (15 and 16-11-2026) | 3.6 |
| Balanced options in NWICU and T2; wins with a minimum margin | Exploratory; specified before being run (19-11-2026) | 3.2, 3.4 |

### 2.1 Data and population

Four credentialed-access PhysioNet databases were used: INSPIRE (Seoul), MIMIC-IV (Boston), eICU-CRD (208 US hospitals) and NWICU (Chicago) (Goldberger et al., 2000; Johnson et al., 2023; Pollard et al., 2018; Lim et al., 2024; Moukheiber et al., 2024). Postoperative adult ICU stays were included.

#### Landmarks

For hypotension and the two new outcomes, a landmark was built every 2 h from admission up to 48 h if the patient had been normotensive in the last hour and the following window was observable. The inputs are those available at that moment: mean arterial pressure (MAP; last, mean, minimum, standard deviation and slope over 6 h), heart rate, vasopressors, sedation, ventilation, available laboratory results, type of surgery and hours since admission. INSPIRE does not record ongoing infusions, and NWICU lacks ventilation and surgical group.

#### Post-ICU length of stay (T2)

The first postoperative stay of each hospitalization with live ICU discharge was included, lasting at least 4 h, with ward follow-up and no return to theatre, recovery, interventional radiology or ICU in the following 6 h; organ donors and treatment limitations known before discharge were excluded. The inputs are the demographic, surgical and ICU-stay data available at discharge (supplement S4).

### 2.2 Outcomes

- **Hypotension** in the 6 h after the landmark: hourly median MAP below 65 mmHg in [L, L + 6 h). It is partly autoregressive, because prior MAP is among the inputs (supplement S6).
- **T2**, ordinal with four classes: in-hospital death within 30 days and, in survivors, short, medium or long post-ICU stay (tertiles). In INSPIRE, MIMIC-IV and eICU-CRD.
- **Vasopressor initiation (O1)**: a vasopressor infusion starts in [L, L + 6 h), among landmarks without an ongoing vasopressor. In MIMIC-IV, eICU-CRD and NWICU; INSPIRE does not record infusions.
- **ICU discharge within 24 h (O2)**: the ICU stay ends in (L, L + 24 h]; ICU death counts as no discharge. In all four systems.

O1 and O2 make up the first confirmatory phase and were chosen because they had never been analysed in the project.

### 2.3 External model

For each target, a LightGBM (Ke et al., 2017) was trained in other systems, with hyperparameter search in inner folds and temperature scaling, and then frozen. In hypotension, each system of the INSPIRE, MIMIC-IV and eICU-CRD rotation received the model of the other two, and NWICU received the three rotation models. In T2, a multiclass LightGBM trained in INSPIRE was applied to MIMIC-IV and eICU-CRD. In O1, MIMIC-IV received a model from eICU-CRD, eICU-CRD one from MIMIC-IV and NWICU one from both. In O2, each rotation system received the model of the other two, and NWICU the three. Each combination of external model and target is a unit of evaluation: 6 in hypotension, 2 in T2 and 9 in the first confirmatory phase.

### 2.4 The receiving hospital’s options

With n labelled local patients, the hospital can:

1. Adopt the external model and recalibrate it with an intercept-and-slope logistic regression on its logit (in T2, class-specific intercepts and a common slope).
2. Update it: a LightGBM trained on the local labels that starts from the external model, with its logit (or its log-probabilities in T2) as the initial boosting score.
3. Build an own model: a LightGBM trained from scratch on the local labels.

Updating and building use fixed parameters (learning rate 0.05, 31 leaves, at least 50 observations per leaf, row and column subsampling of 0.8) and early stopping on 20 % of the local patients. Because the result could depend on those parameters, the own model had two variants: a LightGBM with 7, 15 or 31 leaves and 20 or 100 observations per leaf chosen by inner cross-validation, and an L2 logistic regression (C in 0.01, 0.1 and 1; median imputation, missingness indicators, one-hot categories, standardized). Logistic recalibration was fitted by maximum likelihood with step halving (section 2.8).

### 2.5 Sizes, samples and evaluation

In hypotension and the first confirmatory phase, n was 250, 500, 1,000, 2,000 and 4,000 patients, below the smallest training fold (in NWICU, up to 1,000). The patients of each target were split into five folds; within each fold, n patients were drawn at random from the training folds (5 samples up to 1,000 and 3 above), the options were fitted and evaluated on the test fold. Each sample–fold combination represents a hospital (25 or 15 per size). In T2, n ranged from 250 to 8,000 patients from the local development set (18,030 and 17,870 patients; 5 samples up to 2,000 and 3 above), evaluated on a fixed test set (4,963 and 4,725 stays).

The primary metric is log-loss in nats (per landmark or per stay), with AUROC (macro, one-vs-rest, in T2) and net benefit (Vickers & Elkin, 2006) at thresholds fixed before running: 0.10, 0.20 and 0.30 in hypotension; 0.05, 0.10 and 0.20 in O1; 0.30, 0.50 and 0.70 in O2; in T2, 0.02, 0.05 and 0.10 for death and 0.30, 0.40 and 0.50 for long stay or death. The break-even point of one option against another is the smallest n at which it wins in at least 80 % of hospitals; “never” means up to the largest size evaluated.

### 2.6 Diagnosing the type of shift

Following Debray et al. (2015), two diagnostics of the external model were computed in each sample of n patients: the calibration slope, and the difference between the AUROC expected from the case mix (with outcomes simulated from its intercept-recalibrated predictions, 20 repetitions; Vergouwe et al., 2010) and the observed AUROC. A slope below 0.8 or an expected AUROC more than 0.03 above the observed one flags a relation shift; otherwise, a level shift. These thresholds were set after seeing hypotension and T2. With all local patients, the separation between source and target (membership model) and calibration-in-the-large were also measured.

### 2.7 The hospital’s choice

In each simulated hospital, the option was chosen with the data of its sample in four ways:

- **Cross-validation**: 3 patient-grouped folds among adopt, update and build; the option with the lowest log-loss is chosen and refitted with the n patients.
- **Closed testing**: the procedure of Vergouwe et al. (2017), extended to the non-nested steps. The options are fitted on two thirds of the patients and tested top-down on the remaining third (keep, intercept, logistic; then update and then build), with a one-sided z test on the per-patient sum of log-loss differences (α = 0.05).
- **Rule v1**, set after seeing hypotension and T2: with a relation shift, update from 500 patients and adopt below; with a level shift, adopt.
- **Rule v2**, set before the confirmatory phase: with a relation shift, build from 1,000 patients and adopt below; with a level shift, adopt, and update from 4,000.

Regret is the log-loss of the chosen option minus that of the best of the three on the test fold. Because closed testing can stop at keeping the model or at the intercept, its regret can be negative. Alongside the break-even points, we computed the minimum sample size of Riley et al. (2020) for developing a model (criteria 1 to 3; shrinkage 0.9; δ 0.05; intercept precision ±0.05), with as many parameters as columns of the logistic design and the Cox–Snell R² of the adopted model.

### 2.8 First pre-registered confirmatory phase

The pre-registration fixed the units, sizes, options and the four choice procedures, and three hypotheses. Each unit’s regime label is the majority vote of the section 2.6 diagnostic in its samples of 250 to 1,000 patients.

- **H1, the diagnostic anticipates the answer.** In every unit with a relation shift, the own model beats adopting with 2,000 patients or fewer; in every unit with a level shift, it does not beat updating with 4,000 or fewer. It holds if it holds in all; one exception is a partial failure.
- **H2, cross-validation chooses with little risk.** With 1,000 or more patients, its mean regret is 0.002 nats or less in every unit.
- **H3, a fixed rule is enough.** With 1,000 or more patients, the regret of rule v2 does not exceed that of cross-validation by more than 0.002 nats in any unit.

Three readings the pre-registration left open were fixed before running: H2 and H3 are evaluated separately at each size from 1,000 patients; a unit whose sizes do not allow a hypothesis to be decided is reported as not evaluable; and the “own model” of H1 is the fixed-parameter LightGBM. There was one deviation: in one unit (O2 in INSPIRE) the Newton fit of the logistic recalibration, without step control, diverged; it was replaced by the same likelihood with step halving, which gives the same estimate when Newton converges, and the nine units were rerun. The first run is kept in the repository.

### 2.9 Second confirmatory phase: single hospitals, time and harmonization

The second pre-registration (OSF 10.17605/OSF.IO/SAJEX) responded to four limitations raised in an internal review: the simulated hospitals were samples from one database, harmonization was ideal, the options were not balanced, and the diagnostic had been tested only per unit and against different comparators. It defined three sets of units:

- **H, single hospitals.** The 15 eICU-CRD hospitals with at least 600 patients, for hypotension and O2 (30 units), with 100, 250 and 500 local patients and the external model already transported to eICU-CRD.
- **T, time.** MIMIC-IV split by year: patients from 2008–2016 as local data and from 2017–2022 as test set, for the three outcomes (3 units), with 250 to 4,000 patients.
- **M, harmonization errors.** The 8 rotation units, with the external model fed data different from what it expects at four cumulative levels: M0, none; M1, units (lactate, creatinine, haemoglobin and temperature read in another unit); M2, definitions and unrecorded inputs (another MAP aggregation; ventilation and sedation missing); M3, coding (surgical group unmapped and urgency missing). The errors affect only what the external model sees; the hospital’s data, with which it updates and builds, stay as recorded.

#### Balanced options

Updating and building choose the number of iterations by 3-fold inner cross-validation and are refitted on all n patients; a tuned update was added. The best external option is the best of adopt, update and tuned update; the best own option, the best of build, tuned build and logistic regression; both are upper bounds.

#### Hypotheses

“Wins” means lower log-loss in at least 80 % of samples.

- G1: in sets H and T, building does not beat updating at any size evaluated.
- G2: pooling all samples of H, T and M, the proportion in which the best own option beats the best external option is higher in samples flagged by the diagnostic than in unflagged ones (risk difference with a unit-clustered bootstrap 95 % CI that excludes 0).
- G3: in set M, that proportion increases from M0 to M3 (one-sided Cochran–Armitage trend test, stratified by unit through the Mantel extension, p < 0.05) and, in M3 with 4,000 patients, building beats updating in at least half of the 8 units.
- G4: in the cells of T and M with at least 1,000 patients, the cross-validation regret has a median of 0.002 nats or less and a 90th percentile of 0.005 or less, and does not exceed that of closed testing in at least 75 % of cells.

### 2.10 Sensitivity analyses

#### Sensitivity analyses (exploratory)

Specified in the decision log before being run, after the internal review of the second phase: the 7 NWICU units and the 2 T2 units with the balanced options of the second phase, which together with the 8 M0 units cover the 17 units of the first part; and a re-reading of the second-phase samples, without refitting models, that only counts a win when the log-loss difference exceeds 0, 0.001 or 0.002 nats.

### 2.11 Statistical analysis

The decision analyses are summarized over the simulated hospitals, without formal tests: a hospital gets a single sample, and the proportion of hospitals in which each option wins is the relevant reading for it. In the second phase, G2 and G3 were tested formally: G2 with the risk difference and its unit-clustered bootstrap 95 % CI, and G3 with a Cochran–Armitage trend test stratified by unit (Mantel extension) over the four harmonization levels. Because that test treats each unit’s samples as independent, a unit-clustered bootstrap CI of the proportion at each level was added descriptively. Contrasts with all local patients use patient bootstrap CIs (1,000 to 2,000 replicates). Calibration is described with calibration-in-the-large, the slope and the ICI (Van Calster et al., 2016). No a priori sample size was calculated; the full cohorts were used. Risk of bias was self-assessed with PROBAST+AI (Moons et al., 2025; supplement S7).

### 2.12 Code and data

The results of the exploratory phase and the first phase come from version 0.6 of the code, which fixes the defects found by an internal audit (5-11-2026; supplement S1); those of the second phase and the sensitivity analyses come from later code on the same branch, at the recorded date of their run. Only aggregate results are published, with no cells under 10 patients. The full repository will be archived on Zenodo with a DOI [pending: must exist before submission].

## 3. Results

### 3.1 Cohorts

For hypotension, 1,032,668 landmarks from 70,128 patients were analysed; 6-h prevalence was 13.2 % in INSPIRE, 30.7 % in MIMIC-IV, 19.3 % in eICU-CRD and 12.9 % in NWICU. For T2, 12,663 stays from 11,808 patients were included in INSPIRE, 24,768 from 23,162 in MIMIC-IV and 23,700 from 22,963 in eICU-CRD. Among landmarks without an ongoing vasopressor, vasopressor initiation (O1) had a prevalence of 2.2 % in MIMIC-IV (305,427 landmarks), 2.6 % in eICU-CRD (433,173) and 2.4 % in NWICU (26,874). ICU discharge within 24 h (O2) had a prevalence of 58.7 % in INSPIRE, 36.5 % in MIMIC-IV, 41.8 % in eICU-CRD and 48.6 % in NWICU (Table 1).

**Table 1.** Cohorts.

| **System** | **Role** | **Landmarks** | **Patients** | **Hypotension at 6 h** |
|---|---|---|---|---|
| INSPIRE | Rotation (source and target) | 148,293 | 11,631 | 13.2 % |
| MIMIC-IV | Rotation (source and target) | 387,158 | 24,464 | 30.7 % |
| eICU-CRD | Rotation (source and target) | 466,384 | 32,032 | 19.3 % |
| NWICU | Target only | 30,833 (2,061 stays) | 2,001 | 12.9 % |
| *Post-ICU length of stay (T2).* |  |  |  |  |
| **System** | **Role** | **Stays** | **Patients** | **Local development / test** |
| INSPIRE | Source | 12,663 | 11,808 | — |
| MIMIC-IV | Target | 24,768 | 23,162 | 18,030 patients / 4,963 stays |
| eICU-CRD | Target | 23,700 | 22,963 | 17,870 patients / 4,725 stays |

### 3.2 Building versus starting from the external model

In 15 of the 17 units, the main own model did not beat the updated external model at any size; in the 9 units of the first confirmatory phase, updating beat adopting from 250 to 1,000 patients (Table 2).

**Table 2.** Smallest number of local patients with which an option wins in at least 80 % of simulated hospitals; “never”, up to the largest size evaluated (4,000; 1,000 in NWICU; 8,000 in T2). Regime: majority vote of the diagnostic in samples of 250 to 1,000 patients. Second-to-last column: own-model variant (main, tuned LightGBM or L2 logistic regression) that beats the better of adopting and updating in at least 80 % of hospitals, and its mean log-loss advantage. Last column (exploratory sensitivity analysis): the same units with the balanced options of the second phase and no harmonization errors (rotation: set M, level M0, with 250, 1,000 and 4,000 patients; NWICU: 250, 500 and 1,000; T2: 250 to 8,000), with the mean advantage of building. Hypotension and T2, exploratory; O1 and O2, pre-registered.

| **Unit** | **Regime** | **Update beats adopt** | **Own beats adopt** | **Own beats update** | **Own-model variant that beats the best external option (nats)** | **Build beats update with balanced options** |
|---|---|---|---|---|---|---|
| Hypotension, INSPIRE | Level | 1,000 | 2,000 | never | none | never |
| Hypotension, MIMIC-IV | Level | 2,000 | 4,000 | never | none | never |
| Hypotension, eICU-CRD | Level | 4,000 | never | never | none | never |
| Hypotension, NWICU (3 models) | Level | never (≤ 1,000) | never | never | none | never (≤ 1,000) |
| T2, MIMIC-IV | Relation | 1,000 | 1,000 | 1,000 | main own model from 1,000 (0.011 to 0.017) | 1,000 (0.013 to 0.018) |
| T2, eICU-CRD | Relation | 1,000 | 500 | 250 | main own model from 500 (0.008 to 0.018) | 250 (0.005 to 0.025) |
| O1, MIMIC-IV (from eICU-CRD) | Relation | 1,000 | 2,000 | never | logistic from 500 and tuned from 2,000 (≤ 0.002) | never |
| O1, eICU-CRD (from MIMIC-IV) | Level | 500 | 1,000 | never | tuned from 1,000 (≤ 0.002) | 4,000 (0.0003) |
| O1, NWICU | Level | 1,000 | never (≤ 1,000) | never | none | never (≤ 1,000) |
| O2, INSPIRE | Relation | 250 | 250 | never | logistic with 250 and 500 (0.024 and 0.011) | 4,000 (0.002) |
| O2, MIMIC-IV | Level | 1,000 | 2,000 | never | none | never |
| O2, eICU-CRD | Level | 500 | 2,000 | never | none | never |
| O2, NWICU (3 models) | Level | 500 to 1,000 | 500, 1,000 and never | never | none | never (≤ 1,000) |

#### Hypotension

The own model beat the adopted one from 2,000 patients in INSPIRE and from 4,000 in MIMIC-IV, by at most 0.005 nats, and never in eICU-CRD or NWICU. It did not beat the updated one at any size or in any unit, not even with tuned hyperparameters.

#### T2

The own model beat the adopted one from 1,000 patients in all samples (0.033 and 0.032 nats; 0.089 and 0.077 with 8,000), and the updated one from 1,000 patients in MIMIC-IV and from 250 in eICU-CRD (0.007 to 0.028 nats). In net benefit for long stay or death, it beat the adopted one by 1.4 to 3.5 per 100 patients from 1,000.

#### First confirmatory phase

The main own model did not beat the updated one in any of the 9 units up to 4,000 patients (1,000 in NWICU); with 4,000, its mean disadvantage was 0.0001 to 0.0015 nats in the rotation units with a level shift. The variants beat the best external option in O1 in MIMIC-IV and in eICU-CRD, by 0.002 nats or less, and in O2 in INSPIRE with 250 and 500 patients (logistic regression; 0.024 and 0.011 nats). Updating improved the net benefit of adopting at the 0.50 threshold by 1.2 to 2.3 per 100 patients from 1,000 in O2 in MIMIC-IV and eICU-CRD, and by 8.1 to 9.6 in O2 in INSPIRE.

### 3.3 Pre-registered hypotheses

H1 held as pre-registered; H2 and H3 did not.

| **Hypothesis** | **Units meeting it** | **Units failing** | **Not evaluable** | **Verdict** |
|---|---|---|---|---|
| H1, the diagnostic anticipates the answer | 5 | 0 | 4 | Holds |
| H2, cross-validation with regret ≤ 0.002 nats | 6 | 3 | 0 | Does not hold |
| H3, rule v2 within ≤ 0.002 nats of cross-validation | 2 | 7 | 0 | Does not hold |

The diagnostic flagged a relation shift in O1 in MIMIC-IV (97 % of samples of 250 to 1,000 patients) and in O2 in INSPIRE (75 %), and a level shift in the other seven (0 % to 29 %). In the two units with a relation shift, the own model beat the adopted one with 2,000 and 250 patients; in the three level-shift units with sizes up to 4,000, it did not beat the updated one. The four NWICU units were not evaluable for H1, because they only reach 1,000 patients.

H2 failed in O2 in eICU-CRD (0.0021 nats with 1,000 patients) and in two O2 units in NWICU (0.0028 and 0.0045). In the others, the cross-validation regret was a median of 0.0007 nats with 1,000 or more patients. H3 failed in seven units: with 1,000 and 2,000 patients, rule v2 adopted in level-shift units where updating was better, with an excess regret over cross-validation of 0.0046 to 0.0332 nats; with 4,000 patients, when the rule switches to updating, the excess was 0.0002 nats or less. The first run, before the recalibration was corrected, gave the same verdicts.

### 3.4 Second confirmatory phase: single hospitals, time and harmonization

All four hypotheses held (Table 3).

**Table 3.** Hypotheses of the second confirmatory phase (OSF SAJEX).

| **Hypothesis** | **Result** | **Verdict** |
|---|---|---|
| G1. Building does not beat updating in H and T | 0 exceptions in 33 units (30 single-hospital units of H, up to 500 patients; 3 units of T, up to 4,000) | Holds |
| G2. The per-sample diagnostic flags when the own model wins | Pooling H, T and M: risk difference 0.37 (95 % CI 0.23 to 0.51); sensitivity 0.53, specificity 0.83, positive predictive value 0.58, negative 0.79; 3,280 samples. Without induced errors: 0.10 (−0.01 to 0.20; exploratory, Table 4) | Holds |
| G3. Harmonization errors erode the external model’s advantage | Best own beats best external in 24 %, 81 %, 90 % and 90 % of samples from M0 to M3 (trend z = 16.7, p < 0.001; with unit-clustered bootstrap, 95 % CI 8 % to 43 % in M0 and 61 % to 95 % in M1; increase from M0 to M1 in all 8 units); in M3 with 4,000 patients, building beats updating in 8 of 8 units | Holds |
| G4. Cross-validation chooses at a bounded cost | 73 cells of T and M: median regret 0.0001 nats and 90th percentile 0.0011; no higher than that of closed testing in 90 % of cells. A less demanding criterion than H2, pre-registered after it failed | Holds |

#### Single hospitals (H)

In the 30 single-hospital units of eICU-CRD (15 hospitals, two outcomes), building did not beat updating with 100, 250 or 500 patients, and the best own option did not beat the best external option in any of them. Updating beat adopting in 12 of the 30 units, from 100 to 500 patients, and in none of the other 18 up to 500.

#### Time (T)

With 2008–2016 patients as local data and 2017–2022 patients as test set, building did not beat updating up to 4,000 patients in any of the three outcomes; updating beat adopting from 250 and 500 patients in two of them.

#### Harmonization errors (M)

Building beat updating in 2 of 8 units without error (M0, with 4,000 patients: O2 in INSPIRE and O1 in eICU-CRD), in 7 of 8 with unit (M1) and definition (M2) errors, and in 8 of 8 with coding errors (M3); in the three O2 units, from 250 patients from M1 onwards.

#### Sensitivity analyses (exploratory)

With balanced options, building did not beat updating in any of the 7 NWICU units up to 1,000 patients; in T2 it did from 1,000 patients in MIMIC-IV and from 250 in eICU-CRD, by 0.012 to 0.025 nats up to 4,000 patients (Table 2). Requiring a 0.002-nat margin, the own model won in 12 % of the single-hospital samples (15 % without margin) and in 4 % of the M0 samples (24 %); the risk difference of the diagnostic was 0.08 (95 % CI −0.03 to 0.17) in single hospitals and 0.07 (−0.02 to 0.15) without induced errors. With a margin of 0, the registered figures are reproduced.

#### Diagnostic accuracy by scenario (exploratory)

Computed with the same estimator as G2 within each scenario (Table 4).

**Table 4.**
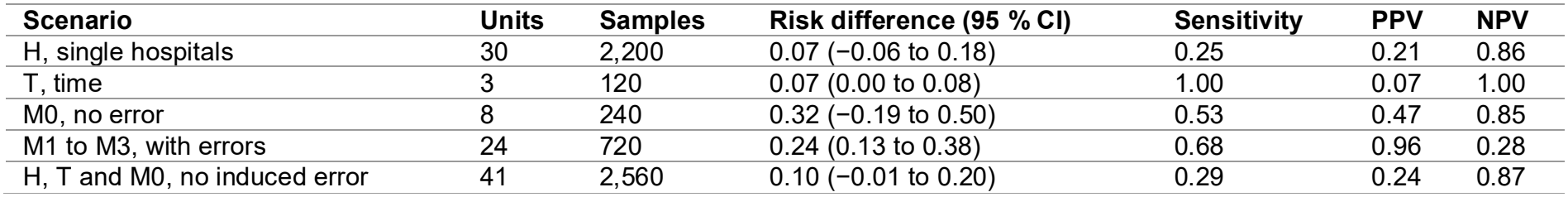
Shift diagnostic by second-phase scenario. Risk difference of the best own option winning between flagged and unflagged samples, with unit-clustered bootstrap 95 % CI. With 3 units (T), the clustered bootstrap does not give an interpretable interval. A sample counts as an own-model win with any log-loss margin; the re-reading with a 0.002-nat margin is described in the text.

| **Scenario** | **Units** | **Samples** | **Risk difference (95 % CI)** | **Sensitivity** | **PPV** | **NPV** |
|---|---|---|---|---|---|---|
| H, single hospitals | 30 | 2,200 | 0.07 (−0.06 to 0.18) | 0.25 | 0.21 | 0.86 |
| T, time | 3 | 120 | 0.07 (0.00 to 0.08) | 1.00 | 0.07 | 1.00 |
| M0, no error | 8 | 240 | 0.32 (−0.19 to 0.50) | 0.53 | 0.47 | 0.85 |
| M1 to M3, with errors | 24 | 720 | 0.24 (0.13 to 0.38) | 0.68 | 0.96 | 0.28 |
| H, T and M0, no induced error | 41 | 2,560 | 0.10 (−0.01 to 0.20) | 0.29 | 0.24 | 0.87 |

### 3.5 Choosing from the local sample

#### Cross-validation

In hypotension, its mean regret was at most 0.0009 nats in all units and sizes. In T2 it was right in all eICU-CRD samples from 1,000 patients and MIMIC-IV samples from 2,000; with 250 to 500 patients, its regret reached 0.025 nats. In the first confirmatory phase, with 1,000 or more patients, it had a median of 0.0007 nats and a maximum of 0.0045.

#### Closed testing

It had more regret than cross-validation in every unit–size combination of the exploratory phase (0.0003 to 0.0076 nats in hypotension and 0.002 to 0.049 in T2) and in 28 of 37 in the first confirmatory phase (median 0.0026 nats with 1,000 or more patients). With few patients it mostly stopped at keeping the model or at the intercept, and in T2 it chose updating when the own model was best.

#### Rules

In the first confirmatory phase, with 1,000 or more patients, the median regret was 0.0087 nats with rule v1 and 0.0068 with v2. In hypotension, rule v1 coincided with always adopting; in T2 it chose updating when the own model was best.

#### Riley sample size

The criteria of Riley et al. (2020) required 107 to 257 patients in hypotension, where the own model beat the adopted one with 2,000 to 4,000 or never, and 6,062 and 9,449 in T2 (long stay or death), where it won with 500 to 1,000. In the first confirmatory phase they required 135 to 1,130 patients.

### 3.6 Type of shift

In all outcomes, the membership model almost completely separated source from target (AUROC 0.95 to 1.00). In hypotension, the calibration slope of the external model was 0.94 to 0.97 in the rotation and 1.09 to 1.14 in NWICU, with the observed AUROC within 0.025 of the expected one. In T2 it was 0.76 and 0.54, with the observed macro AUROC 0.046 and 0.094 below the expected one.

In samples of 250 to 1,000 patients, the diagnostic flagged a relation shift in 27 of 30 T2 samples and in 6 of 450 hypotension samples. Within each unit, the sample diagnostics did not correlate with the difference between the own and the adopted model (Spearman −0.22 to +0.23).

## 4. Discussion

### 4.1 Main findings

For a hospital that receives an external model, this study supports a procedure rather than a single answer. Choosing by cross-validation in the local sample cost at most thousandths of a nat and outperformed closed testing and fixed rules in both pre-registered phases. The usual shift diagnostics did not indicate when to build, except when the external model’s inputs were broken, and a harmonization error weighed more than any other difference. With the number of patients a hospital has, starting from the external model was the best option or came within thousandths of a nat of it: with balanced options, building beat updating in 4 of 17 units, two of them with a relation shift (the two post-ICU length-of-stay targets) and the other two by 0.002 nats or less with 4,000 patients. In the 30 single-hospital units of eICU-CRD, with up to 500 patients, recalibrating was often enough: updating won in 12.

The two pre-registered phases confirmed the core and qualified the rest. H1 held as pre-registered, although it compares each arm with a different option; the informative reading of the diagnostic is that of the second phase. H2 and H3 did not hold, and G4 re-tested cross-validation with a less demanding criterion, pre-registered after seeing H2 fail, which did hold. Balanced options also removed an inconsistency of the first phase: in ICU discharge in INSPIRE, building came to win with 4,000 patients, and not only with 250 and 500, as expected from a relation shift.

### 4.2 What this study adds

That an external model is usually a better starting point than an own model is not new (Johnson et al., 2018; Tranchellini et al., 2026; Bohlen et al., 2026). This study’s contribution is narrower and, in our view, more useful to whoever has to decide. First, it tests in a pre-registered way, in two phases and in outcomes never analysed before in the project, how to choose among the three options with machine-learning models, and extends to them the closed testing procedure of Vergouwe et al. (2017). Second, it tests as a guide for building the shift diagnostics derived from the framework of Debray et al. (2015), with a negative result outside harmonization errors. Third, it measures the effect of controlled harmonization errors, a common situation at deployment that cross-database studies usually exclude. Fourth, it gives magnitudes in log-loss and net benefit with balanced options, in single hospitals and over time.

The weight of these conclusions rests on the design rather than on the size of the effects: two pre-registrations with the hypotheses, operational readings and deviations dated before running; the hypotheses that did not hold (H2 and H3) reported as such; a second phase designed to answer the limitations of the first; sensitivity analyses specified before being run, which repeated the 17 units with balanced options and re-read the wins with a minimum margin; and the aggregates, code and logs, all public.

### 4.3 Why updating is usually enough

When the target differs mainly in the level of risk, the external model already ranks patients well: recalibrating it corrects its level with one or two parameters, and updating it adds what is specific to the target without losing what was learned in other centres, whereas an own model has to relearn that ranking with hundreds or a few thousand patients. When the relation between predictors and outcome changes, the external ranking is partly wrong and no monotone recalibration fixes it: in post-ICU length of stay, recalibration corrected the level, but the macro AUROC stayed at 0.689 and 0.642, and starting from that ranking was a burden even for updating.

The second situation in which building wins depends on the data the model receives. If the external model reads lactate in another unit, a pressure aggregated in another way or an unmapped variable, its score no longer means what it meant, and a model trained on the hospital’s properly recorded data beats it. This was expected; what set M adds is its size. The indicated action is not to build but to fix the mapping and repeat the choice; building is only the alternative when the input cannot be fixed, as with a vendor’s closed model.

The diagnostic helps less than G2 suggests. In M, the induced errors break the external model and a slope below 0.8 detects them almost by construction. Without them, the diagnostic barely changed the prior probability that building would win: in single hospitals, the own model won in 15 % of samples, and the predictive values (0.21 and 0.86) were almost those that these proportions would give without any diagnostic. What G2 confirms is that the diagnostic detects broken external models, not relation shifts in real data.

### 4.4 An operational guide for the receiving hospital

We propose this order as an operational guide. It rests on the two pre-registered phases; the figures are those of this study and depend on prevalence, the number of inputs and the strength of the shift.

| **Step** | **What to do** | **Local patients in this study** |
|---|---|---|
| 1. Check the inputs | Verify that the external model receives its inputs with the units, definitions and coding it expects. If not, fix the mapping and re-evaluate; build an own model only if the input cannot be fixed (for example, with a closed model) | With unit errors, the best own model beat the best external one in 81 % of samples, against 24 % without errors |
| 2. Recalibrate | Adopt the external model and recalibrate it (intercept, or intercept and slope) | 250 patients were enough to calibrate it; in single hospitals with up to 500 patients, recalibrating was often enough (updating won in 12 of 30) |
| 3. Update | With more labels, update the external model with local data instead of replacing it | Updating beat recalibrating from 250 to 1,000 in the pre-registered units; with balanced options, building came within 0.002 nats or less of updating with 4,000 |
| 4. Choose | Compare the options, with an own model among them when there are thousands of patients, by patient-grouped cross-validation in the local sample; do not decide by fixed size thresholds or by the shift diagnostic | Median regret of 0.0001 to 0.0007 nats with 1,000 or more patients; outside harmonization errors, the diagnostic barely changed the probability that building would win |

### 4.5 Relation to previous work

That a local model needs thousands of patients to match an external one had been observed in the ICU (Johnson et al., 2018; Bohlen et al., 2026), and retraining a source model usually beat training from scratch (Tranchellini et al., 2026). Davis et al. (2019) showed in simulations that the type of drift determines the type of update, and Yao et al. (2026) corrected with intercept and slope the transport of early deterioration prediction across three of our databases. The closed testing procedure of Vergouwe et al. (2017) tends to stop at recalibration with small samples (Van Calster et al., 2017; Schnellinger et al., 2021); extended to machine learning, it had more regret than cross-validation, especially when building was best. The sample-size rules of Riley et al. (2020) answer another question, how many patients avoid overfitting a new model, and did not help to decide against an available external model.

### 4.6 Clinical relevance of the magnitudes

With hundreds of thousands of landmarks, very small differences become statistically clear without clinical consequence, and AUROC is insensitive to changes that alter decisions (Cook, 2007). The advantages of building under a level shift were thousandths of a nat, with no appreciable change in net benefit, and do not offset developing, validating and maintaining an own model. Updating did have a visible effect in ICU discharge (1.2 to 2.3 more net true positives per 100 patients in MIMIC-IV and eICU-CRD, and 8.1 to 9.6 in INSPIRE), as did building in post-ICU length of stay (1.4 to 3.5).

### 4.7 Limitations

- **Few scenarios with a relation shift.** The exception rests on three scenarios, two of them exploratory (the two T2 targets and ICU discharge in INSPIRE). The NWICU units are not populations independent of the rotation and only reach 1,000 patients; the single eICU-CRD hospitals, only 500.
- **Refuted hypotheses, or hypotheses with little room to fail.** H2 failed by small margins and H3 clearly; G4, which replaces H2, is less demanding and was pre-registered after seeing it fail. G1 could hardly fail: H only reaches 500 patients and T is 3 units. The diagnostic thresholds were set with the exploratory data, and the per-scenario analysis is exploratory and post hoc.
- **Options and estimates.** In the first part, updating used fixed parameters and only the own model had tuned variants; the balanced version of the 17 units is a post hoc exploratory analysis. In the second phase, the best option of each type was chosen on the test set, and the maximum over the more diverse own variants is more optimistic. Per-sample wins count any margin; re-reading them with a 0.002-nat margin did not change the conclusions.
- **Generalization.** All external models are LightGBM; the four databases are public, from ICUs and harmonized by a single team, which favours starting from the external model; and the harmonization errors are simulated, not those of a real integration.
- **Outcomes with their own limitations.** Hypotension is partly autoregressive (Enevoldsen & Vistisen, 2022); a LightGBM with MAP alone reached 94 % to 103 % of the gain of the full model (supplement S6). Vasopressor initiation is rare (2 % to 3 %), and length of stay and discharge depend on organizational decisions.
- **Reproducibility.** An internal audit fixed defects in version 0.5; the second phase and the sensitivity analyses use later code on the same branch. The dates of what was specified before running can only be verified with the repository archive on Zenodo.

## 5. Conclusion

For a hospital that receives a prediction model developed in other centres, this study does not offer a threshold but a procedure supported by two pre-registered phases: check that the model receives its inputs as it expects them and fix them if not; recalibrate it with a few hundred patients; update it when there are more; and choose among the options, with an own model among them when there are thousands of patients, by cross-validation in the local sample, which cost at most thousandths of a nat. Building clearly beat starting from the external model only when the relation between predictors and outcome changed, and the calibration slope and the expected AUROC were not enough to anticipate it. These are narrow answers, but tested in a pre-registered way, with the failed hypotheses reported and all aggregates public; the relation-shift exception needs more outcomes and systems to be delimited.

**Figure 1.**
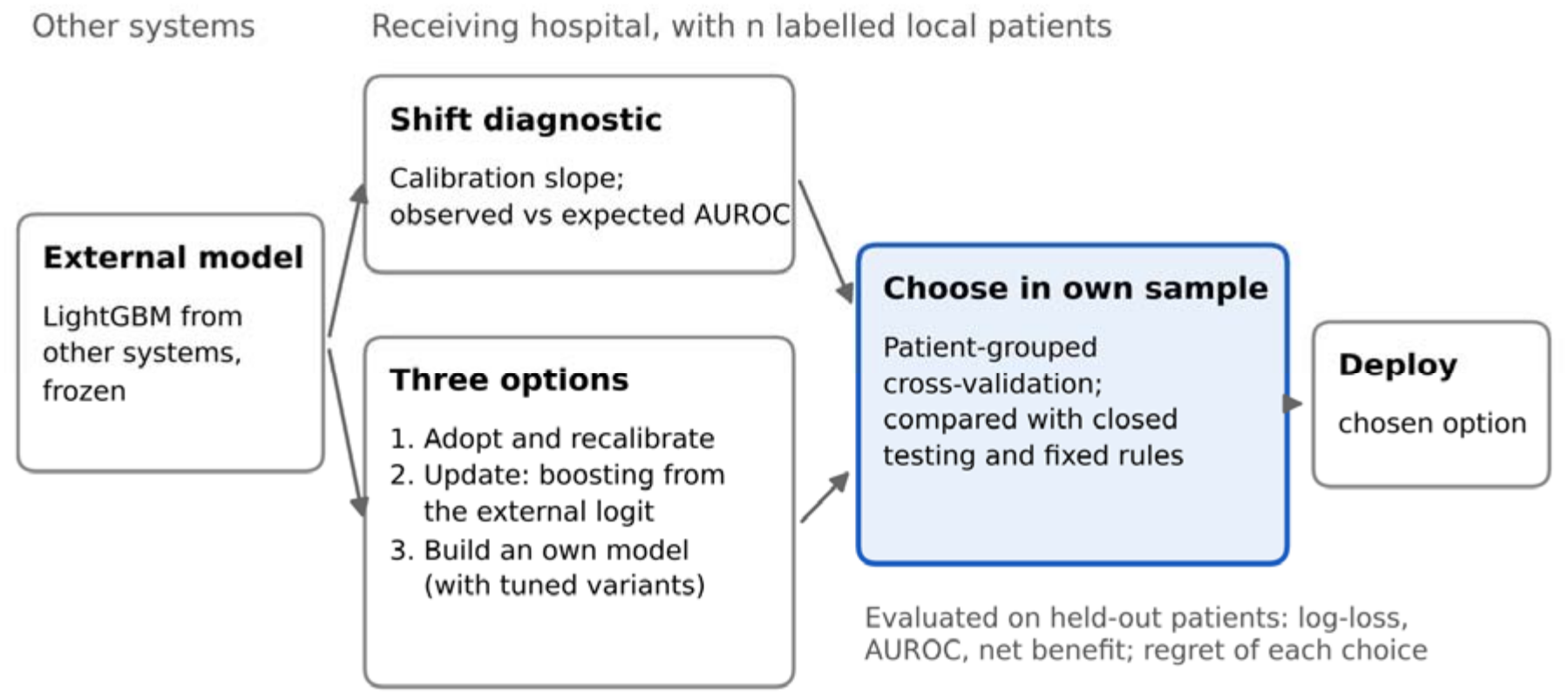
Study design. A model developed in other systems arrives frozen at the receiving hospital. With n labelled patients, the hospital diagnoses the type of shift (calibration slope and observed versus expected AUROC), compares the three options by cross-validation in its sample (adopt and recalibrate, update, build an own model) and deploys the chosen one.

**Figure 2.**
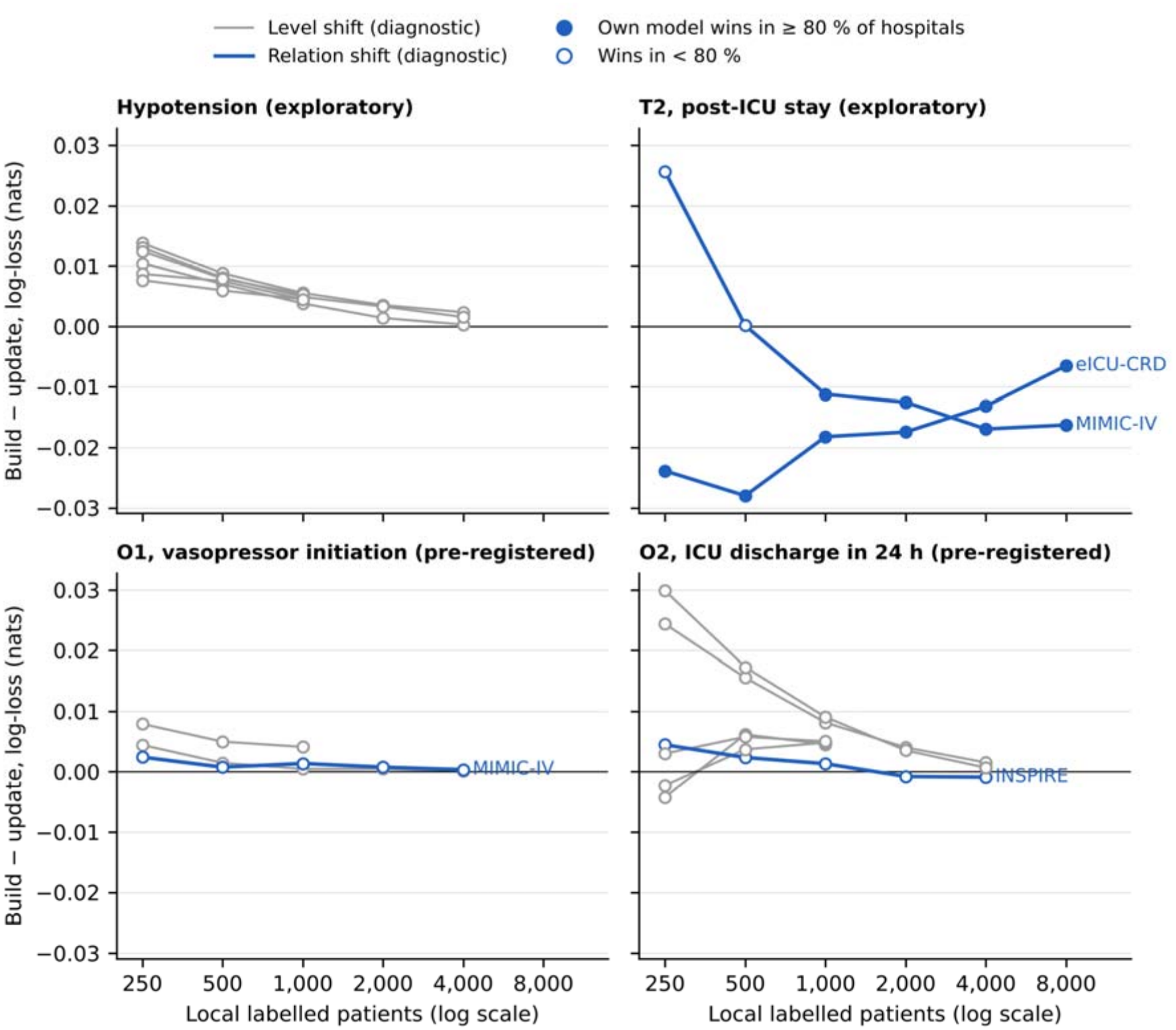
Building versus updating. Mean log-loss difference between the own model (LightGBM from scratch, fixed parameters) and the external model updated with local data, by number of local patients, in the 17 units: hypotension and post-ICU length of stay (exploratory) and vasopressor initiation and ICU discharge within 24 h (pre-registered). Above 0, updating is better. Blue: units with a relation shift according to the diagnostic; grey: level shift. Filled point: the own model wins in at least 80 % of simulated hospitals (25 or 15 per size; 5 or 3 samples in T2).

## Data Availability

The databases are available from PhysioNet to credentialed users and are not redistributed.
Aggregate results behind every number are in the code repository
https://github.com/ramsestein/perisim1_study

https://physionet.org/content/inspire/1.4.2/

https://physionet.org/content/mimiciv/3.1/

https://physionet.org/content/eicu-crd/2.0/

https://physionet.org/content/nwicu-northwestern-icu/0.1.0/

## Declarations

**Pre-registrations.** All on OSF:

- exploratory phase (hypotension and T2): not pre-registered; specified in writing in the decision log before being run;
- first confirmatory phase (vasopressor initiation and ICU discharge within 24 h): 10.17605/OSF.IO/YPBVH;
- second confirmatory phase (single eICU-CRD hospitals, temporal split of MIMIC-IV and harmonization levels): 10.17605/OSF.IO/SAJEX.

Deviations are dated in docs/DECISIONS.md.

## Data availability

The data come from credentialed-access PhysioNet resources and are not redistributed. Only aggregate results are published, with no cells under 10 patients, in the article repository (github.com/ramsestein/perisim1_study, folder results) and in the project repository (folder results/review).

## Code availability

Article repository, with the aggregates, analysis scripts, pre-registrations and web version: github.com/ramsestein/perisim1_study. Project repository: github.com/ramsestein/perisim (branch distill, which holds the code of the three phases, their decision logs and the aggregates in results/review). The work on similarity-based adaptation (kNN-NCA and its comparison with PRAM) is published separately (Cayuela et al., 2026) with its own repository, github.com/ramsestein/perisim_knn_nca.

## Ethics

This is a secondary use of four de-identified databases, under PhysioNet credentialed access and its data use agreements. Each database has its own ethics approval, with a waiver of informed consent:

- **MIMIC-IV:** institutional review boards of Beth Israel Deaconess Medical Center and the Massachusetts Institute of Technology (Johnson et al., 2023).
- **eICU-CRD:** exempt from review by the MIT board owing to its retrospective design and certified de-identification (Pollard et al., 2018).
- **INSPIRE:** institutional review board of Seoul National University Hospital (Lim et al., 2024).
- **NWICU:** institutional review boards of Beth Israel Deaconess Medical Center and MIT, and the Northwestern University board, which also waived consent on minimal-risk grounds; data release was approved by the Northwestern Medicine Data Steward (Moukheiber et al., 2024).

## Patient and public involvement

Patients and the public were not involved in the design, analysis or writing. This is a retrospective study of public de-identified databases.

## Contributions (CRediT)

[To be completed.]

## Use of AI tools

AI assistants were used to write code and draft the manuscript; the authors reviewed all analyses and text and are accountable for them.

## Supplementary material

Provided as a separate file (Supplementary material, S1–S10):

- **S1.** Version 0.5 versus 0.6 and audit changes.
- **S2.** TRIPOD+AI checklist.
- **S3.** Full calibration and net-benefit differences.
- **S4.** Another outcome: post-ICU length of stay and death (T2).
- **S5.** Per-fold pipeline and automatic leakage check.
- **S6.** Analyses added after the internal review: learning curves, recalibration steps, cohort, usage, autoregressive outcome and what travels in hypotension.
- **S7.** Self-assessment of risk of bias and applicability with PROBAST+AI.
- **S8.** Adopt, update or build: full tables by unit and size, and policies.
- **S9.** Semi-synthetic shift map: tables by target.
- **S10.** Second confirmatory phase: results by unit, hospital, period and harmonization level; diagnostic accuracy by scenario; and sensitivity analyses (balanced options in NWICU and T2, wins with a minimum margin).

