## supplement for "Recalibrate, update or build: how a hospital that receives a prediction model should decide. A study in four ICU databases with two pre-registered confirmatory phases"

Aggregate figures only; no cell comes from fewer than 10 patients. Log-loss in nats. Unless stated otherwise, the exploratory phase and the first confirmatory phase use version 0.6 of the code, and the second phase and the sensitivity analyses use later code on the same branch. Each table’s source file in the article repository (github.com/ramsestein/perisim1_study, folder results) or in the project repository (github.com/ramsestein/perisim, branch distill, folder results/review) is given with it.

### S1. Version 0.5 versus 0.6 and audit changes

Version 0.6 fixes the defects found by an audit of the repository software (5-11-2026; six independent reviews, each finding reproduced with synthetic data or with the published aggregates). The audit was carried out before the analyses of this article; all of them were run with version 0.6 or later. The changes that affect the cohorts and models of this article are:

- **“Ongoing” states.** In v0.5, ongoing vasopressor, sedation and ventilation could be set by records made after the landmark, above all with eICU-CRD infusions. In v0.6 only earlier records count, and eICU-CRD infusion stops close the interval. This changes the inputs of every model and the definition of vasopressor initiation (O1).
- **Times.** MIMIC-IV laboratory results are dated when the result is available (storetime), not at sampling. Death in the window counts only if it occurs in the ICU.
- **Reproducibility.** LightGBM runs deterministically, and transport checks the hash of the frozen code.
- **Privacy.** Counts from 1 to 9 were suppressed in the published results, with complementary suppression.

The version 0.5 results, which concern a separate analysis of retrieval-based adaptation (Cayuela et al., 2026), are kept in the project repository and are not used here.

### S2. TRIPOD+AI checklist

Provisional mapping between the TRIPOD+AI domains (Collins et al., 2024) and the article. Before submission it must be moved to the official template with its item numbering.

| **Domain** | **Where** | **Status** |
| --- | --- | --- |
| Title: type of study, population, outcome | Title | Covered |
| Structured abstract | Abstract | Covered |
| Background, rationale and objectives | 1 | Covered |
| Data sources, period and setting | 2.1, Table 1 | Covered; the dates of each database are missing |
| Participants: inclusion criteria | 2.1 | Covered |
| Outcome: definition and window | 2.2 | Covered |
| Predictors: definition and time of measurement | 2.1, variable document in the repository | Covered |
| Sample size | 2.11, 3.5 | Full cohorts, no a priori calculation; the Riley et al. (2020) sizes are reported against the observed break-even points |
| Missing data | 2.4, variable document | Covered (LightGBM handles missing values natively; the logistic variant imputes medians and adds missingness indicators) |
| Model: type, hyperparameters, selection | 2.3, 2.4, 2.9 | Covered |
| Development/evaluation split and external validation | 2.3, 2.5, 2.9 | Covered: patient-level folds, transport between systems, single hospitals and a temporal split |
| Performance measures: discrimination, calibration and clinical utility | 2.5, 2.11, S3 | Covered |
| Model updating or recalibration | 2.4, 2.7, S6 | Covered; it is the subject of the article |
| Fairness and subgroup analyses | — | Not done for the adopt, update or build decision; the vasopressor stratum is described in S6 |
| Patient and public involvement | Declarations | Not done; declared |
| Participant flow and characteristics | 3.1, Table 1 | Partial; a flow diagram is missing |
| Performance with confidence intervals | 3, S3, S6, S10 | Covered for the contrasts with all local patients and for G2 and G3; the decision analyses are summarized as proportions of simulated hospitals (2.11) |
| Interpretation, limitations and intended use | 4 | Covered |
| Pre-registration and deviations | 2, 2.8, Declarations | Covered |
| Data, code and model availability | Declarations | Covered |
| Funding and competing interests | Declarations | Covered |

Risk of bias and applicability: self-assessment with PROBAST+AI in S7.

### S3. Full calibration and net-benefit differences

**S3.1 Calibration of the external model in hypotension, with all local labels.** Exploratory (project repository, results/review/review_N_*.json, block N1). The LightGBM transported to each target, before and after recalibration, and the updated and own LightGBM fitted with all the local labels of each fold’s training folds; evaluated on the test folds. CITL = calibration-in-the-large (intercept on the logit scale with the slope fixed at 1; 0 is ideal). Slope: 1 is ideal. ICI: mean absolute difference between predicted and smoothed observed probability.

| **Target** | **Arm** | **CITL** | **Slope** | **ICI** | **Log-loss** | **AUROC** |
| --- | --- | --- | --- | --- | --- | --- |
| INSPIRE | Transported, not recalibrated | −0.312 | 0.938 | 0.0321 | 0.3288 | 0.788 |
| INSPIRE | Intercept recalibration | 0.000 | 0.938 | 0.0047 | 0.3239 | 0.788 |
| INSPIRE | Logistic recalibration | 0.000 | 1.000 | 0.0032 | 0.3237 | 0.788 |
| INSPIRE | Isotonic recalibration | 0.000 | 0.991 | 0.0004 | 0.3239 | 0.787 |
| INSPIRE | Updated (boosting from the logit) | −0.003 | 0.992 | 0.0011 | 0.3162 | 0.801 |
| INSPIRE | Own model (from scratch) | +0.005 | 1.013 | 0.0014 | 0.3161 | 0.802 |
| MIMIC-IV | Transported, not recalibrated | +0.402 | 0.972 | 0.0601 | 0.5107 | 0.789 |
| MIMIC-IV | Intercept recalibration | 0.000 | 0.972 | 0.0052 | 0.4980 | 0.789 |
| MIMIC-IV | Logistic recalibration | 0.000 | 1.000 | 0.0024 | 0.4979 | 0.789 |
| MIMIC-IV | Isotonic recalibration | 0.000 | 0.996 | 0.0003 | 0.4979 | 0.788 |
| MIMIC-IV | Updated (boosting from the logit) | −0.002 | 0.991 | 0.0017 | 0.4905 | 0.796 |
| MIMIC-IV | Own model (from scratch) | −0.002 | 1.000 | 0.0010 | 0.4907 | 0.796 |
| eICU-CRD | Transported, not recalibrated | −0.400 | 0.967 | 0.0510 | 0.3986 | 0.810 |
| eICU-CRD | Intercept recalibration | 0.000 | 0.967 | 0.0034 | 0.3884 | 0.810 |
| eICU-CRD | Logistic recalibration | 0.000 | 1.000 | 0.0003 | 0.3883 | 0.810 |
| eICU-CRD | Isotonic recalibration | 0.000 | 0.997 | 0.0002 | 0.3885 | 0.810 |
| eICU-CRD | Updated (boosting from the logit) | −0.001 | 0.992 | 0.0011 | 0.3849 | 0.814 |
| eICU-CRD | Own model (from scratch) | +0.001 | 1.001 | 0.0009 | 0.3853 | 0.814 |
| NWICU (model from MIMIC-IV + eICU-CRD) | Transported, not recalibrated | −0.815 | 1.139 | 0.0944 | 0.3441 | 0.815 |
| NWICU (model from MIMIC-IV + eICU-CRD) | Intercept recalibration | 0.000 | 1.135 | 0.0084 | 0.3074 | 0.814 |
| NWICU (model from MIMIC-IV + eICU-CRD) | Logistic recalibration | 0.000 | 0.997 | 0.0032 | 0.3067 | 0.814 |
| NWICU (model from MIMIC-IV + eICU-CRD) | Isotonic recalibration | 0.000 | 0.968 | 0.0014 | 0.3078 | 0.812 |
| NWICU (model from MIMIC-IV + eICU-CRD) | Updated (boosting from the logit) | −0.090 | 0.963 | 0.0087 | 0.3093 | 0.811 |
| NWICU (model from MIMIC-IV + eICU-CRD) | Own model (from scratch) | −0.001 | 1.065 | 0.0064 | 0.3110 | 0.808 |
| NWICU (model from INSPIRE + eICU-CRD) | Transported, not recalibrated | −0.480 | 1.092 | 0.0509 | 0.3188 | 0.814 |
| NWICU (model from INSPIRE + eICU-CRD) | Intercept recalibration | 0.000 | 1.089 | 0.0058 | 0.3071 | 0.814 |
| NWICU (model from INSPIRE + eICU-CRD) | Logistic recalibration | 0.000 | 0.998 | 0.0039 | 0.3067 | 0.814 |
| NWICU (model from INSPIRE + eICU-CRD) | Isotonic recalibration | +0.001 | 0.970 | 0.0014 | 0.3079 | 0.812 |
| NWICU (model from INSPIRE + eICU-CRD) | Updated (boosting from the logit) | −0.096 | 0.986 | 0.0094 | 0.3081 | 0.812 |
| NWICU (model from INSPIRE + eICU-CRD) | Own model (from scratch) | −0.001 | 1.065 | 0.0064 | 0.3110 | 0.808 |
| NWICU (model from INSPIRE + MIMIC-IV) | Transported, not recalibrated | −0.899 | 1.128 | 0.1063 | 0.3537 | 0.813 |
| NWICU (model from INSPIRE + MIMIC-IV) | Intercept recalibration | 0.000 | 1.125 | 0.0078 | 0.3084 | 0.812 |
| NWICU (model from INSPIRE + MIMIC-IV) | Logistic recalibration | 0.000 | 0.997 | 0.0045 | 0.3078 | 0.812 |
| NWICU (model from INSPIRE + MIMIC-IV) | Isotonic recalibration | −0.001 | 0.968 | 0.0015 | 0.3085 | 0.810 |
| NWICU (model from INSPIRE + MIMIC-IV) | Updated (boosting from the logit) | −0.067 | 0.957 | 0.0070 | 0.3092 | 0.810 |
| NWICU (model from INSPIRE + MIMIC-IV) | Own model (from scratch) | −0.001 | 1.065 | 0.0064 | 0.3110 | 0.808 |

**S3.2 Net-benefit differences in the first confirmatory phase.** Pre-registered thresholds (0.05, 0.10 and 0.20 in O1; 0.30, 0.50 and 0.70 in O2). Mean over simulated hospitals of the difference in net benefit against adopting, in net true positives per 100 patients (results/confirmatory/phase1_*.json). “Best own variant”: the best of the main, tuned and logistic own models in each hospital.

| **Unit** | **n** | **Thresholds** | **Update − adopt (per 100)** | **Own − adopt (per 100)** | **Best own variant − adopt (per 100)** |
| --- | --- | --- | --- | --- | --- |
| O1, MIMIC-IV | 250 | 0.05 / 0.10 / 0.20 | +0.1 / 0.0 / −0.1 | 0.0 / +0.1 / 0.0 | +0.1 / +0.1 / 0.0 |
| O1, MIMIC-IV | 500 | 0.05 / 0.10 / 0.20 | +0.1 / 0.0 / −0.2 | 0.0 / +0.1 / 0.0 | +0.2 / +0.2 / 0.0 |
| O1, MIMIC-IV | 1,000 | 0.05 / 0.10 / 0.20 | +0.2 / +0.1 / −0.1 | +0.1 / +0.1 / 0.0 | +0.2 / +0.2 / 0.0 |
| O1, MIMIC-IV | 2,000 | 0.05 / 0.10 / 0.20 | +0.2 / +0.2 / 0.0 | +0.2 / +0.2 / 0.0 | +0.3 / +0.3 / 0.0 |
| O1, MIMIC-IV | 4,000 | 0.05 / 0.10 / 0.20 | +0.3 / +0.2 / 0.0 | +0.3 / +0.2 / 0.0 | +0.3 / +0.3 / 0.0 |
| O1, eICU-CRD | 250 | 0.05 / 0.10 / 0.20 | −0.1 / 0.0 / 0.0 | −0.2 / −0.1 / 0.0 | +0.1 / +0.1 / 0.0 |
| O1, eICU-CRD | 500 | 0.05 / 0.10 / 0.20 | 0.0 / +0.1 / +0.1 | 0.0 / +0.1 / +0.1 | +0.2 / +0.2 / +0.1 |
| O1, eICU-CRD | 1,000 | 0.05 / 0.10 / 0.20 | +0.1 / +0.2 / +0.1 | +0.2 / +0.2 / +0.1 | +0.3 / +0.3 / +0.2 |
| O1, eICU-CRD | 2,000 | 0.05 / 0.10 / 0.20 | +0.3 / +0.3 / +0.2 | +0.3 / +0.3 / +0.2 | +0.3 / +0.4 / +0.2 |
| O1, eICU-CRD | 4,000 | 0.05 / 0.10 / 0.20 | +0.3 / +0.4 / +0.3 | +0.4 / +0.4 / +0.3 | +0.4 / +0.4 / +0.3 |
| O1, NWICU | 250 | 0.05 / 0.10 / 0.20 | +0.1 / 0.0 / −0.1 | −0.3 / −0.1 / 0.0 | 0.0 / +0.1 / 0.0 |
| O1, NWICU | 500 | 0.05 / 0.10 / 0.20 | +0.1 / +0.1 / 0.0 | −0.1 / 0.0 / 0.0 | +0.1 / +0.1 / +0.1 |
| O1, NWICU | 1,000 | 0.05 / 0.10 / 0.20 | +0.2 / +0.1 / 0.0 | 0.0 / 0.0 / 0.0 | +0.1 / +0.1 / 0.0 |
| O2, INSPIRE | 250 | 0.30 / 0.50 / 0.70 | +1.3 / +5.3 / +13.8 | +0.9 / +4.6 / +14.0 | +1.8 / +7.2 / +17.6 |
| O2, INSPIRE | 500 | 0.30 / 0.50 / 0.70 | +2.0 / +6.8 / +17.7 | +1.8 / +6.6 / +18.2 | +2.3 / +7.6 / +20.3 |
| O2, INSPIRE | 1,000 | 0.30 / 0.50 / 0.70 | +2.9 / +8.1 / +20.4 | +2.7 / +8.0 / +20.9 | +2.8 / +8.3 / +21.5 |
| O2, INSPIRE | 2,000 | 0.30 / 0.50 / 0.70 | +3.4 / +8.8 / +22.1 | +3.4 / +8.9 / +22.6 | +3.4 / +8.9 / +22.7 |
| O2, INSPIRE | 4,000 | 0.30 / 0.50 / 0.70 | +3.8 / +9.6 / +23.4 | +3.8 / +9.6 / +23.6 | +3.8 / +9.6 / +23.7 |
| O2, MIMIC-IV | 250 | 0.30 / 0.50 / 0.70 | −0.6 / +0.1 / 0.0 | −1.7 / −1.6 / −1.5 | −1.1 / −1.0 / −0.5 |
| O2, MIMIC-IV | 500 | 0.30 / 0.50 / 0.70 | −0.4 / +0.5 / +0.2 | −1.0 / −0.6 / −0.4 | −0.6 / −0.2 / −0.1 |
| O2, MIMIC-IV | 1,000 | 0.30 / 0.50 / 0.70 | +0.1 / +1.2 / +0.5 | −0.2 / +0.6 / −0.1 | 0.0 / +0.7 / +0.3 |
| O2, MIMIC-IV | 2,000 | 0.30 / 0.50 / 0.70 | +0.5 / +1.8 / +0.8 | +0.3 / +1.5 / +0.6 | +0.4 / +1.6 / +0.7 |
| O2, MIMIC-IV | 4,000 | 0.30 / 0.50 / 0.70 | +0.8 / +2.3 / +0.9 | +0.7 / +2.3 / +1.0 | +0.7 / +2.3 / +1.0 |
| O2, eICU-CRD | 250 | 0.30 / 0.50 / 0.70 | 0.0 / +0.4 / −1.1 | −2.2 / −1.8 / −0.6 | −1.1 / −0.7 / −0.7 |
| O2, eICU-CRD | 500 | 0.30 / 0.50 / 0.70 | +0.1 / +0.6 / −0.6 | −1.2 / −0.5 / −0.3 | −0.6 / +0.3 / +0.1 |
| O2, eICU-CRD | 1,000 | 0.30 / 0.50 / 0.70 | +0.2 / +1.3 / −0.2 | −0.4 / +0.7 / +0.3 | −0.1 / +1.2 / +0.5 |
| O2, eICU-CRD | 2,000 | 0.30 / 0.50 / 0.70 | +0.4 / +1.9 / +0.3 | +0.1 / +1.5 / +0.7 | +0.2 / +1.7 / +0.8 |
| O2, eICU-CRD | 4,000 | 0.30 / 0.50 / 0.70 | +0.6 / +2.3 / +0.9 | +0.4 / +2.2 / +1.2 | +0.5 / +2.3 / +1.2 |
| O2, NWICU (MIMIC-IV + eICU-CRD model) | 250 | 0.30 / 0.50 / 0.70 | −2.0 / −1.4 / −1.3 | −0.9 / −2.9 / −1.4 | −0.2 / −0.1 / −1.2 |
| O2, NWICU (MIMIC-IV + eICU-CRD model) | 500 | 0.30 / 0.50 / 0.70 | −0.2 / +1.2 / −0.5 | −0.5 / +0.1 / −1.0 | +0.1 / +1.6 / −0.5 |
| O2, NWICU (MIMIC-IV + eICU-CRD model) | 1,000 | 0.30 / 0.50 / 0.70 | +0.3 / +2.0 / +0.1 | 0.0 / +1.4 / +0.1 | +0.2 / +2.2 / +0.3 |
| O2, NWICU (INSPIRE + eICU-CRD model) | 250 | 0.30 / 0.50 / 0.70 | −1.4 / +1.5 / −0.8 | −0.5 / +0.8 / −1.5 | +0.1 / +2.9 / −0.9 |
| O2, NWICU (INSPIRE + eICU-CRD model) | 500 | 0.30 / 0.50 / 0.70 | 0.0 / +3.4 / +0.4 | 0.0 / +2.7 / −0.3 | +0.4 / +4.0 / +0.1 |
| O2, NWICU (INSPIRE + eICU-CRD model) | 1,000 | 0.30 / 0.50 / 0.70 | +0.8 / +4.5 / +0.5 | +0.5 / +4.3 / +0.2 | +0.7 / +4.9 / +0.5 |
| O2, NWICU (INSPIRE + MIMIC-IV model) | 250 | 0.30 / 0.50 / 0.70 | −1.4 / −0.6 / −1.2 | −1.1 / −2.5 / −1.7 | −0.4 / −0.2 / −1.7 |
| O2, NWICU (INSPIRE + MIMIC-IV model) | 500 | 0.30 / 0.50 / 0.70 | −0.4 / +0.2 / −1.2 | −0.5 / −0.5 / −1.5 | −0.1 / +0.6 / −1.7 |
| O2, NWICU (INSPIRE + MIMIC-IV model) | 1,000 | 0.30 / 0.50 / 0.70 | 0.0 / +1.8 / −0.6 | 0.0 / +1.1 / −1.1 | +0.1 / +1.4 / −0.9 |

### S4. Another outcome: post-ICU length of stay and death (T2)

**Definition.** Ordinal outcome with four classes, from best to worst: short, medium or long post-ICU hospital stay (tertiles among survivors) and in-hospital death within 30 days. Cohort: the first postoperative stay of each hospitalization with live ICU discharge, lasting at least 4 h, with ward follow-up and no return to theatre, recovery, interventional radiology or ICU in the following 6 h; organ donors and treatment limitations known before discharge were excluded. Inputs: demographic, surgical and ICU-stay data available at discharge.

**Models.** A multiclass LightGBM trained in INSPIRE (source) was applied to MIMIC-IV and eICU-CRD (targets). Adopting recalibrates it with class-specific intercepts and a common slope on its log-probabilities; updating starts the multiclass boosting from those log-probabilities; the own model is a multiclass LightGBM from scratch. In each target, the local development set (18,030 and 17,870 patients) supplies the samples of 250 to 8,000 patients, and a fixed test set (4,963 and 4,725 stays) evaluates them; 5 samples up to 2,000 patients and 3 above. Primary metric: mean log-loss per stay; secondary: macro AUROC (one-vs-rest) and net benefit for death (0.02, 0.05 and 0.10) and for long stay or death (0.30, 0.40 and 0.50).

**Status.** An earlier analysis of T2, on another question, was registered locally (LOCAL-PREREG-T2-20261027); the adopt, update or build analysis of this article was specified in the decision log on 17-11-2026, before being run, and is exploratory. The full tables are in S8.1 and, with balanced options, in S10.5.

**Shift.** The external model’s calibration slope was 0.76 in MIMIC-IV and 0.54 in eICU-CRD, and its observed macro AUROC was 0.046 and 0.094 below the expected one; after recalibration, the macro AUROC was 0.689 and 0.642. The diagnostic flagged a relation shift in 27 of 30 samples of 250 to 1,000 patients.

### S5. Per-fold pipeline and leakage checks

What data each supervised step sees when fold f of target X is evaluated (hypotension and the first confirmatory phase; the second phase uses the same scheme within each set).

| **Step** | **Data used** | **Sees fold f?** |
| --- | --- | --- |
| External LightGBM: hyperparameter search, fit and temperature scaling | Patients of the source systems (inner folds) | No (other systems) |
| Sample of n local patients | Drawn from the training folds of X | No |
| Adopt: logistic recalibration | The n patients | No |
| Update and build: fit and early stopping | The n patients (80 % fit, 20 % early stopping); in the second phase, iterations chosen by inner 3-fold patient-grouped cross-validation and refit on the n patients | No |
| Tuned and logistic own variants: hyperparameters | Inner cross-validation within the n patients | No |
| Shift diagnostic (slope, expected and observed AUROC) | The n patients | No |
| Choice: cross-validation, closed testing and rules | The n patients (3 patient-grouped folds; closed testing, two thirds and one third) | No |
| Evaluation | Fold f | — |

Folds are formed by patient, so no patient has landmarks on both sides. In T2 the test set is fixed and separate from the development set from which the samples are drawn. In the second phase, set H evaluates each hospital on its own patients outside the sample, and set T evaluates on the patients of 2017–2022. The repository’s automated tests check that no input carries a timestamp after its cutoff (tests/test_no_leakage.py) and, for the retrieval chain of the separate paper, that no supervised step sees the evaluated fold (tests/test_review_analyses.py). There is no dedicated automated test for the adopt, update or build chain; its separation follows from drawing the samples only from the training folds.

### S6. Analyses added after the internal review

Exploratory, with the plan dated in the decision log (15 and 16-11-2026) before being run; hypotension, version 0.6 (project repository, scripts/review_analyses.py; results in results/review/review_N_*.json and review.md). Six units: the three rotation targets and NWICU with each of the three rotation models. Patient bootstrap (1,000 replicates).

**S6.1 Learning curves for recalibration.** Smallest number of local patients (grid 50, 100, 250, 500, 1,000, 2,000, 4,000 and 8,000; 20 draws each) at which the 90th percentile of the ICI of the recalibrated external model is 0.01 or less.

| **Target** | **Intercept** | **Logistic** | **Spline** | **Isotonic** |
| --- | --- | --- | --- | --- |
| INSPIRE | 250 | 500 | 250 | 500 |
| MIMIC-IV | 250 | 250 | 250 | 250 |
| eICU-CRD | 250 | 250 | 250 | 500 |
| NWICU (model from MIMIC-IV + eICU-CRD) | 1,000 | 250 | 250 | 250 |
| NWICU (model from INSPIRE + eICU-CRD) | 100 | 250 | 250 | 250 |
| NWICU (model from INSPIRE + MIMIC-IV) | 250 | 100 | 250 | 250 |

**S6.2 Recalibration steps and re-estimation by number of local patients.** Mean log-loss and AUROC on the test folds of the external model recalibrated in the intercept or logistically, updated, or replaced by an own model, fitted with n local patients (“all”: every label of the training folds).

| **Target** | **n** | **Intercept: log-loss / AUROC** | **Logistic: log-loss / AUROC** | **Update: log-loss / AUROC** | **Own model: log-loss / AUROC** |
| --- | --- | --- | --- | --- | --- |
| INSPIRE | 100 | 0.3266 / 0.783 | 0.3277 / 0.783 | 0.3325 / 0.776 | 0.3503 / 0.735 |
| INSPIRE | 500 | 0.3243 / 0.787 | 0.3243 / 0.787 | 0.3242 / 0.789 | 0.3310 / 0.775 |
| INSPIRE | 2,000 | 0.3239 / 0.788 | 0.3237 / 0.788 | 0.3198 / 0.795 | 0.3212 / 0.793 |
| INSPIRE | all | 0.3239 / 0.788 | 0.3237 / 0.788 | 0.3162 / 0.801 | 0.3161 / 0.802 |
| MIMIC-IV | 100 | 0.4990 / 0.788 | 0.4993 / 0.788 | 0.5069 / 0.781 | 0.5331 / 0.751 |
| MIMIC-IV | 500 | 0.4982 / 0.788 | 0.4985 / 0.788 | 0.5006 / 0.787 | 0.5078 / 0.779 |
| MIMIC-IV | 2,000 | 0.4980 / 0.789 | 0.4980 / 0.789 | 0.4949 / 0.792 | 0.4986 / 0.788 |
| MIMIC-IV | all | 0.4980 / 0.789 | 0.4979 / 0.789 | 0.4905 / 0.796 | 0.4907 / 0.796 |
| eICU-CRD | 100 | 0.3888 / 0.809 | 0.3894 / 0.809 | 0.4064 / 0.792 | 0.4223 / 0.765 |
| eICU-CRD | 500 | 0.3888 / 0.810 | 0.3887 / 0.810 | 0.3937 / 0.808 | 0.4010 / 0.794 |
| eICU-CRD | 2,000 | 0.3885 / 0.810 | 0.3884 / 0.810 | 0.3882 / 0.811 | 0.3918 / 0.806 |
| eICU-CRD | all | 0.3884 / 0.810 | 0.3883 / 0.810 | 0.3849 / 0.814 | 0.3853 / 0.814 |
| NWICU (model from MIMIC-IV + eICU-CRD) | 100 | 0.3087 / 0.812 | 0.3084 / 0.812 | 0.3159 / 0.807 | 0.3284 / 0.777 |
| NWICU (model from MIMIC-IV + eICU-CRD) | 500 | 0.3078 / 0.814 | 0.3070 / 0.814 | 0.3114 / 0.807 | 0.3185 / 0.795 |
| NWICU (model from MIMIC-IV + eICU-CRD) | all | 0.3074 / 0.814 | 0.3067 / 0.814 | 0.3093 / 0.811 | 0.3110 / 0.808 |
| NWICU (model from INSPIRE + eICU-CRD) | 100 | 0.3073 / 0.813 | 0.3080 / 0.813 | 0.3161 / 0.799 | 0.3415 / 0.752 |
| NWICU (model from INSPIRE + eICU-CRD) | 500 | 0.3075 / 0.813 | 0.3073 / 0.813 | 0.3125 / 0.806 | 0.3221 / 0.790 |
| NWICU (model from INSPIRE + eICU-CRD) | all | 0.3071 / 0.814 | 0.3067 / 0.814 | 0.3081 / 0.812 | 0.3110 / 0.808 |
| NWICU (model from INSPIRE + MIMIC-IV) | 100 | 0.3091 / 0.811 | 0.3091 / 0.811 | 0.3224 / 0.800 | 0.3330 / 0.769 |
| NWICU (model from INSPIRE + MIMIC-IV) | 500 | 0.3090 / 0.811 | 0.3083 / 0.811 | 0.3122 / 0.806 | 0.3187 / 0.796 |
| NWICU (model from INSPIRE + MIMIC-IV) | all | 0.3084 / 0.812 | 0.3078 / 0.812 | 0.3092 / 0.810 | 0.3110 / 0.808 |

**S6.3 Cohort.** Windows excluded because no hour had a MAP value: 0.8 % (INSPIRE), 1.3 % (MIMIC-IV and eICU-CRD) and 1.6 % (NWICU). With sustained hypotension (≥ 2 h; prevalence 5.2 % to 15.5 %) as outcome, the recalibrated external LightGBM had an AUROC of 0.808 to 0.846. In the vasopressor stratum (results/exploratory/hypotension/vaso_strata.md), the recalibrated external model was worse than the own and the updated models with all local labels in MIMIC-IV and eICU-CRD, more so in landmarks with an ongoing vasopressor (0.013 to 0.015 nats), while in NWICU it had a lower log-loss than both in both strata (−0.0078 to 0.0000 nats; several intervals include 0); in INSPIRE the stratum could not be formed, because INSPIRE does not record infusions.

**S6.4 Use.** Per episode (first hypotension episode of each stay), with a threshold of 0.20, the recalibrated external LightGBM (all local labels) detected 60 % to 89 % of the episodes ahead of time, with a median lead of 2 to 3 h and 1.7 to 4.0 false alerts per patient-day (with 0.10, 83 % to 97 % and 3.7 to 6.0); per-unit figures are in results/review/review.md.

**S6.5 Autoregressive outcome and what travels.** Hypotension is partly autoregressive, because prior MAP is among the inputs. A LightGBM with only the MAP inputs and time since admission, developed in the same source systems, transported and recalibrated logistically, reached most of the gain of the full model over the local prevalence (“share of the gain”; a share of 0.80 or more was fixed beforehand as the reading “what travels is MAP”). A model with every input except MAP reached a small share.

| **Target** | **MAP-only LightGBM: share of the gain (logistic / isotonic)** | **Without MAP: share** | **MAP-only − full, log-loss (95 % CI)** | **AUROC MAP-only / full** | **Share with last MAP ≥ 75 mmHg (logistic)** |
| --- | --- | --- | --- | --- | --- |
| INSPIRE | 1.03 / 1.03 | 0.04 | −0.0022 (−0.0030 to −0.0014) | 0.791 / 0.788 | 1.04 |
| MIMIC-IV | 0.94 / 0.94 | 0.30 | +0.0068 (+0.0063 to +0.0075) | 0.781 / 0.789 | 0.94 |
| eICU-CRD | 0.96 / 0.96 | 0.17 | +0.0037 (+0.0033 to +0.0043) | 0.805 / 0.810 | 0.95 |
| NWICU (model from MIMIC-IV + eICU-CRD) | 0.94 / 0.93 | 0.19 | +0.0044 (+0.0021 to +0.0067) | 0.806 / 0.814 | 0.93 |
| NWICU (model from INSPIRE + eICU-CRD) | 0.94 / 0.93 | 0.19 | +0.0043 (+0.0025 to +0.0061) | 0.806 / 0.814 | 0.95 |
| NWICU (model from INSPIRE + MIMIC-IV) | 0.95 / 0.94 | 0.21 | +0.0038 (+0.0015 to +0.0061) | 0.805 / 0.812 | 0.94 |

**S6.6 Shift between source and target.** Membership model (separation of source and target landmarks), the external model’s calibration and the AUROC expected from the case mix (Vergouwe et al., 2010).

| **Target** | **Membership AUROC** | **Prevalence, source / target** | **CITL (slope 1) / slope** | **AUROC source, apparent / expected** | **AUROC target, observed / expected after recalibration** |
| --- | --- | --- | --- | --- | --- |
| INSPIRE | 1.00 | 24.5 % / 13.2 % | −0.31 / 0.94 | 0.828 / 0.813 | 0.788 / 0.802 |
| MIMIC-IV | 0.95 | 17.8 % / 30.7 % | +0.40 / 0.97 | 0.833 / 0.815 | 0.789 / 0.794 |
| eICU-CRD | 0.96 | 25.8 % / 19.3 % | −0.40 / 0.97 | 0.831 / 0.815 | 0.810 / 0.816 |
| NWICU (model from MIMIC-IV + eICU-CRD) | 1.00 | 24.5 % / 12.9 % | −0.82 / 1.14 | 0.828 / 0.813 | 0.815 / 0.790 |
| NWICU (model from INSPIRE + eICU-CRD) | 1.00 | 17.8 % / 12.9 % | −0.48 / 1.09 | 0.833 / 0.815 | 0.814 / 0.796 |
| NWICU (model from INSPIRE + MIMIC-IV) | 1.00 | 25.8 % / 12.9 % | −0.90 / 1.13 | 0.831 / 0.815 | 0.813 / 0.789 |

### S7. Self-assessment of risk of bias and applicability with PROBAST+AI

The authors’ self-assessment with PROBAST+AI (Moons et al., 2025), in its two parts. Development = the external LightGBM in the source systems and the local options fitted with the n patients; evaluation = their comparison on the target’s test patients. Applicability is judged for the article’s question (a hospital receiving a model for postoperative adult ICU patients). Before submission it must be reviewed by someone who did not take part in the analysis.

| **Domain** | **Risk of bias: development** | **Risk of bias: evaluation** | **Applicability** | **Reason** |
| --- | --- | --- | --- | --- |
| Participants and data sources | Low | Low | Some concerns | Retrospective databases with the same inclusion criteria in the four systems. eICU-CRD mixes 208 heterogeneous hospitals; NWICU does not record ventilation or surgical group, and INSPIRE does not record infusions. The simulated hospitals of the first part are resamples of one database; the second phase adds single hospitals and a temporal split. |
| Predictors | Low | Low | Some concerns | Defined with the same pipeline and available at the landmark. Harmonization was carried out by a single team, which favours the external model; set M simulates its errors, but not those of a real integration. |
| Outcome | Some concerns | Some concerns | Low | Hypotension is objective (MAP) but derived from the same signal as several predictors (S6.5). Length of stay and ICU discharge depend on organizational decisions. MAP measurement frequency differs between systems. |
| Analysis | Low | Some concerns | — | Development: patient-grouped folds, inner tuning and early stopping within the sample (S5). Evaluation: large test sets, pre-registered hypotheses and readings, deviations dated; but the diagnostic thresholds were set after seeing the exploratory phase, the first part compared unbalanced options, in the second phase the best option of each type is chosen on the test set (an upper bound), and several analyses are exploratory or post hoc. |
| **Overall** | **Some concerns** | **Some concerns** | **Some concerns** | With one domain at “some concerns”, the overall judgement cannot be “low”; no domain was judged at high risk. |

### S8. Adopt, update or build: full tables by unit and size, and policies

**S8.1 Exploratory phase: hypotension and T2.** Exploratory (decision log, 17-11-2026; results/exploratory/hypotension/own_vs_external.md and results/exploratory/t2/t2_own.md). Mean test-set log-loss (per landmark in hypotension and per stay in T2). “Wins”: percentage of simulated hospitals (sample × fold in hypotension; sample in T2) in which the option has the lower log-loss. Regret: log-loss of the chosen option minus that of the best of the three, averaged over hospitals. CV: choice by 3-fold cross-validation in the local sample; rule (v1): slope < 0.8 or expected − observed AUROC > 0.03 → update with ≥ 500 patients, otherwise adopt.

| **Unit** | **n** | **Hospitals** | **Adopt** | **Update** | **Own** | **Own beats adopt (%)** | **Update beats adopt (%)** | **CV correct (%)** | **CV regret** | **Rule regret** | **Always-adopt regret** | **Always-own regret** |
| --- | --- | --- | --- | --- | --- | --- | --- | --- | --- | --- | --- | --- |
| Hypotension, INSPIRE | 250 | 25 | 0.3249 | 0.3261 | 0.3366 | 0 | 28 | 72 | 0.0004 | 0.0004 | 0.0004 | 0.0121 |
| Hypotension, INSPIRE | 500 | 25 | 0.3241 | 0.3243 | 0.3313 | 0 | 48 | 60 | 0.0005 | 0.0006 | 0.0006 | 0.0077 |
| Hypotension, INSPIRE | 1,000 | 25 | 0.3239 | 0.3220 | 0.3258 | 16 | 92 | 64 | 0.0009 | 0.0020 | 0.0021 | 0.0039 |
| Hypotension, INSPIRE | 2,000 | 15 | 0.3238 | 0.3201 | 0.3215 | 100 | 100 | 80 | 0.0002 | 0.0039 | 0.0039 | 0.0016 |
| Hypotension, INSPIRE | 4,000 | 15 | 0.3237 | 0.3185 | 0.3188 | 100 | 100 | 67 | 0.0002 | 0.0054 | 0.0054 | 0.0005 |
| Hypotension, MIMIC-IV | 250 | 25 | 0.4986 | 0.5045 | 0.5176 | 0 | 4 | 96 | 0.0000 | 0.0000 | 0.0000 | 0.0191 |
| Hypotension, MIMIC-IV | 500 | 25 | 0.4982 | 0.5007 | 0.5088 | 0 | 8 | 84 | 0.0002 | 0.0001 | 0.0000 | 0.0106 |
| Hypotension, MIMIC-IV | 1,000 | 25 | 0.4980 | 0.4972 | 0.5022 | 0 | 72 | 36 | 0.0007 | 0.0009 | 0.0009 | 0.0051 |
| Hypotension, MIMIC-IV | 2,000 | 15 | 0.4979 | 0.4952 | 0.4985 | 27 | 100 | 100 | 0.0000 | 0.0027 | 0.0027 | 0.0033 |
| Hypotension, MIMIC-IV | 4,000 | 15 | 0.4979 | 0.4933 | 0.4949 | 100 | 100 | 100 | 0.0000 | 0.0046 | 0.0046 | 0.0016 |
| Hypotension, eICU-CRD | 250 | 25 | 0.3891 | 0.3950 | 0.4089 | 0 | 0 | 96 | 0.0004 | 0.0000 | 0.0000 | 0.0198 |
| Hypotension, eICU-CRD | 500 | 25 | 0.3887 | 0.3928 | 0.4016 | 0 | 0 | 96 | 0.0001 | 0.0000 | 0.0000 | 0.0129 |
| Hypotension, eICU-CRD | 1,000 | 25 | 0.3885 | 0.3904 | 0.3959 | 0 | 0 | 100 | 0.0000 | 0.0000 | 0.0000 | 0.0074 |
| Hypotension, eICU-CRD | 2,000 | 15 | 0.3885 | 0.3882 | 0.3918 | 0 | 73 | 47 | 0.0003 | 0.0004 | 0.0004 | 0.0037 |
| Hypotension, eICU-CRD | 4,000 | 15 | 0.3884 | 0.3870 | 0.3893 | 13 | 100 | 93 | 0.0001 | 0.0014 | 0.0014 | 0.0023 |
| Hypotension, NWICU (model from MIMIC-IV + eICU-CRD) | 250 | 25 | 0.3069 | 0.3151 | 0.3238 | 0 | 0 | 100 | 0.0000 | 0.0000 | 0.0000 | 0.0169 |
| Hypotension, NWICU (model from MIMIC-IV + eICU-CRD) | 500 | 25 | 0.3070 | 0.3121 | 0.3196 | 0 | 8 | 92 | 0.0000 | 0.0000 | 0.0000 | 0.0126 |
| Hypotension, NWICU (model from MIMIC-IV + eICU-CRD) | 1,000 | 25 | 0.3066 | 0.3096 | 0.3141 | 4 | 16 | 80 | 0.0001 | 0.0001 | 0.0001 | 0.0076 |
| Hypotension, NWICU (model from INSPIRE + eICU-CRD) | 250 | 25 | 0.3069 | 0.3120 | 0.3245 | 0 | 4 | 92 | 0.0004 | 0.0000 | 0.0000 | 0.0176 |
| Hypotension, NWICU (model from INSPIRE + eICU-CRD) | 500 | 25 | 0.3068 | 0.3104 | 0.3184 | 0 | 8 | 88 | 0.0002 | 0.0001 | 0.0001 | 0.0116 |
| Hypotension, NWICU (model from INSPIRE + eICU-CRD) | 1,000 | 25 | 0.3067 | 0.3081 | 0.3133 | 0 | 20 | 76 | 0.0004 | 0.0002 | 0.0002 | 0.0068 |
| Hypotension, NWICU (model from INSPIRE + MIMIC-IV) | 250 | 25 | 0.3082 | 0.3167 | 0.3244 | 0 | 4 | 96 | 0.0001 | 0.0001 | 0.0001 | 0.0163 |
| Hypotension, NWICU (model from INSPIRE + MIMIC-IV) | 500 | 25 | 0.3079 | 0.3125 | 0.3185 | 0 | 4 | 92 | 0.0003 | 0.0001 | 0.0001 | 0.0107 |
| Hypotension, NWICU (model from INSPIRE + MIMIC-IV) | 1,000 | 25 | 0.3077 | 0.3090 | 0.3135 | 4 | 32 | 68 | 0.0005 | 0.0004 | 0.0004 | 0.0062 |
| T2, MIMIC-IV | 250 | 5 | 1.0965 | 1.1035 | 1.1292 | 0 | 20 | 20 | 0.0073 | 0.0008 | 0.0008 | 0.0335 |
| T2, MIMIC-IV | 500 | 5 | 1.0942 | 1.1188 | 1.1190 | 0 | 40 | 20 | 0.0251 | 0.0073 | 0.0039 | 0.0286 |
| T2, MIMIC-IV | 1,000 | 5 | 1.0923 | 1.0705 | 1.0593 | 100 | 100 | 80 | 0.0014 | 0.0112 | 0.0330 | 0.0000 |
| T2, MIMIC-IV | 2,000 | 5 | 1.0921 | 1.0513 | 1.0388 | 100 | 100 | 100 | 0.0000 | 0.0279 | 0.0533 | 0.0000 |
| T2, MIMIC-IV | 4,000 | 3 | 1.0919 | 1.0392 | 1.0222 | 100 | 100 | 100 | 0.0000 | 0.0169 | 0.0697 | 0.0000 |
| T2, MIMIC-IV | 8,000 | 3 | 1.0918 | 1.0188 | 1.0025 | 100 | 100 | 100 | 0.0000 | 0.0163 | 0.0893 | 0.0000 |
| T2, eICU-CRD | 250 | 5 | 1.1103 | 1.1455 | 1.1216 | 0 | 0 | 100 | 0.0000 | 0.0000 | 0.0000 | 0.0113 |
| T2, eICU-CRD | 500 | 5 | 1.1099 | 1.1303 | 1.1024 | 80 | 0 | 20 | 0.0113 | 0.0317 | 0.0113 | 0.0037 |
| T2, eICU-CRD | 1,000 | 5 | 1.1048 | 1.0913 | 1.0731 | 100 | 100 | 100 | 0.0000 | 0.0182 | 0.0317 | 0.0000 |
| T2, eICU-CRD | 2,000 | 5 | 1.1034 | 1.0718 | 1.0544 | 100 | 100 | 100 | 0.0000 | 0.0174 | 0.0491 | 0.0000 |
| T2, eICU-CRD | 4,000 | 3 | 1.1034 | 1.0484 | 1.0353 | 100 | 100 | 100 | 0.0000 | 0.0132 | 0.0682 | 0.0000 |
| T2, eICU-CRD | 8,000 | 3 | 1.1036 | 1.0331 | 1.0266 | 100 | 100 | 100 | 0.0000 | 0.0065 | 0.0769 | 0.0000 |

**Sample diagnostics and the own − adopt difference.** Spearman correlation over all simulated hospitals of each unit (slope; expected − observed AUROC): hypotension, INSPIRE 0.05 and −0.02; MIMIC-IV −0.09 and 0.10; eICU-CRD 0.09 and −0.08; NWICU with the MIMIC-IV + eICU-CRD model −0.22 and 0.22, with the INSPIRE + eICU-CRD model −0.13 and 0.16, with the INSPIRE + MIMIC-IV model −0.18 and 0.23; T2, MIMIC-IV −0.01 and −0.17; T2, eICU-CRD 0.18 and −0.13.

**S8.2 First confirmatory phase: vasopressor initiation (O1) and ICU discharge within 24 h (O2).** Pre-registered (OSF 10.17605/OSF.IO/YPBVH; results/confirmatory/phase1_new_outcomes.md). Mean test-fold log-loss per landmark of each option, regret of the four choice procedures (cross-validation, closed testing, rules v1 and v2) and percentage of hospitals in which cross-validation chose the best option. 25 simulated hospitals up to 1,000 patients and 15 above. The first run, before the recalibration deviation (section 2.8), is in results/confirmatory/first_run_deviation/.

| **Unit** | **n** | **Adopt** | **Update** | **Own** | **Own, tuned** | **Own, logistic** | **Regret: CV / closed / v1 / v2** | **CV correct (%)** |
| --- | --- | --- | --- | --- | --- | --- | --- | --- |
| O1, eICU-CRD (model from MIMIC-IV) | 250 | 0.0955 | 0.1031 | 0.1076 | 0.1039 | 0.0960 | 0.0019 / 0.0069 / 0.0012 / 0.0012 | 44 |
| O1, eICU-CRD (model from MIMIC-IV) | 500 | 0.0951 | 0.0928 | 0.0942 | 0.0916 | 0.0912 | 0.0016 / 0.0075 / 0.0030 / 0.0030 | 36 |
| O1, eICU-CRD (model from MIMIC-IV) | 1,000 | 0.0950 | 0.0898 | 0.0903 | 0.0878 | 0.0894 | 0.0010 / 0.0028 / 0.0056 / 0.0056 | 48 |
| O1, eICU-CRD (model from MIMIC-IV) | 2,000 | 0.0948 | 0.0862 | 0.0867 | 0.0850 | 0.0873 | 0.0003 / 0.0023 / 0.0087 / 0.0087 | 47 |
| O1, eICU-CRD (model from MIMIC-IV) | 4,000 | 0.0948 | 0.0842 | 0.0844 | 0.0833 | 0.0869 | 0.0005 / 0.0005 / 0.0108 / 0.0003 | 47 |
| O1, MIMIC-IV (model from eICU-CRD) | 250 | 0.0946 | 0.0964 | 0.0988 | 0.0985 | 0.0952 | 0.0006 / 0.0059 / 0.0003 / 0.0003 | 72 |
| O1, MIMIC-IV (model from eICU-CRD) | 500 | 0.0944 | 0.0967 | 0.0975 | 0.0964 | 0.0929 | 0.0005 / 0.0040 / 0.0024 / 0.0001 | 48 |
| O1, MIMIC-IV (model from eICU-CRD) | 1,000 | 0.0942 | 0.0929 | 0.0943 | 0.0928 | 0.0907 | 0.0012 / 0.0028 / 0.0002 / 0.0016 | 32 |
| O1, MIMIC-IV (model from eICU-CRD) | 2,000 | 0.0940 | 0.0908 | 0.0916 | 0.0900 | 0.0894 | 0.0002 / 0.0026 / 0.0000 / 0.0008 | 67 |
| O1, MIMIC-IV (model from eICU-CRD) | 4,000 | 0.0940 | 0.0895 | 0.0899 | 0.0888 | 0.0888 | 0.0002 / 0.0001 / 0.0001 / 0.0004 | 67 |
| O1, NWICU (model from MIMIC-IV + eICU-CRD) | 250 | 0.0946 | 0.0960 | 0.1039 | 0.1037 | 0.0974 | 0.0011 / 0.0019 / 0.0012 / 0.0012 | 56 |
| O1, NWICU (model from MIMIC-IV + eICU-CRD) | 500 | 0.0946 | 0.0941 | 0.0991 | 0.0990 | 0.0951 | 0.0012 / 0.0017 / 0.0017 / 0.0015 | 48 |
| O1, NWICU (model from MIMIC-IV + eICU-CRD) | 1,000 | 0.0943 | 0.0919 | 0.0960 | 0.0937 | 0.0932 | 0.0006 / 0.0017 / 0.0025 / 0.0025 | 72 |
| O2, eICU-CRD (model from INSPIRE + MIMIC-IV) | 250 | 0.6281 | 0.6299 | 0.6542 | 0.6481 | 0.6489 | 0.0023 / 0.0011 / 0.0028 / 0.0028 | 36 |
| O2, eICU-CRD (model from INSPIRE + MIMIC-IV) | 500 | 0.6262 | 0.6239 | 0.6395 | 0.6332 | 0.6346 | 0.0024 / 0.0033 / 0.0020 / 0.0030 | 36 |
| O2, eICU-CRD (model from INSPIRE + MIMIC-IV) | 1,000 | 0.6259 | 0.6187 | 0.6268 | 0.6225 | 0.6243 | 0.0021 / 0.0066 / 0.0040 / 0.0085 | 72 |
| O2, eICU-CRD (model from INSPIRE + MIMIC-IV) | 2,000 | 0.6254 | 0.6131 | 0.6171 | 0.6147 | 0.6203 | 0.0000 / 0.0035 / 0.0115 / 0.0117 | 100 |
| O2, eICU-CRD (model from INSPIRE + MIMIC-IV) | 4,000 | 0.6252 | 0.6080 | 0.6096 | 0.6088 | 0.6171 | 0.0001 / 0.0014 / 0.0173 / 0.0001 | 87 |
| O2, INSPIRE (model from MIMIC-IV + eICU-CRD) | 250 | 0.6597 | 0.5987 | 0.6031 | 0.5928 | 0.5749 | 0.0076 / 0.0338 / 0.0651 / 0.0651 | 52 |
| O2, INSPIRE (model from MIMIC-IV + eICU-CRD) | 500 | 0.6585 | 0.5695 | 0.5719 | 0.5621 | 0.5587 | 0.0029 / 0.0070 / 0.0240 / 0.0920 | 68 |
| O2, INSPIRE (model from MIMIC-IV + eICU-CRD) | 1,000 | 0.6575 | 0.5471 | 0.5484 | 0.5452 | 0.5532 | 0.0020 / 0.0010 / 0.0267 / 0.0288 | 48 |
| O2, INSPIRE (model from MIMIC-IV + eICU-CRD) | 2,000 | 0.6573 | 0.5326 | 0.5319 | 0.5313 | 0.5474 | 0.0008 / 0.0010 / 0.0346 / 0.0340 | 47 |
| O2, INSPIRE (model from MIMIC-IV + eICU-CRD) | 4,000 | 0.6573 | 0.5229 | 0.5220 | 0.5223 | 0.5456 | 0.0007 / 0.0011 / 0.0015 / 0.0006 | 60 |
| O2, MIMIC-IV (model from INSPIRE + eICU-CRD) | 250 | 0.5639 | 0.5678 | 0.5977 | 0.5909 | 0.5885 | 0.0018 / 0.0085 / 0.0007 / 0.0007 | 68 |
| O2, MIMIC-IV (model from INSPIRE + eICU-CRD) | 500 | 0.5634 | 0.5626 | 0.5799 | 0.5743 | 0.5760 | 0.0022 / 0.0090 / 0.0020 / 0.0022 | 48 |
| O2, MIMIC-IV (model from INSPIRE + eICU-CRD) | 1,000 | 0.5626 | 0.5545 | 0.5635 | 0.5604 | 0.5703 | 0.0017 / 0.0101 / 0.0081 / 0.0081 | 80 |
| O2, MIMIC-IV (model from INSPIRE + eICU-CRD) | 2,000 | 0.5623 | 0.5485 | 0.5521 | 0.5516 | 0.5652 | 0.0000 / 0.0071 / 0.0138 / 0.0138 | 100 |
| O2, MIMIC-IV (model from INSPIRE + eICU-CRD) | 4,000 | 0.5625 | 0.5433 | 0.5439 | 0.5441 | 0.5633 | 0.0006 / 0.0004 / 0.0196 / 0.0004 | 47 |
| O2, NWICU (model from MIMIC-IV + eICU-CRD) | 250 | 0.6605 | 0.6872 | 0.6830 | 0.6803 | 0.6675 | 0.0023 / 0.0013 / 0.0006 / 0.0006 | 84 |
| O2, NWICU (model from MIMIC-IV + eICU-CRD) | 500 | 0.6594 | 0.6589 | 0.6650 | 0.6589 | 0.6573 | 0.0040 / 0.0047 / 0.0040 / 0.0040 | 32 |
| O2, NWICU (model from MIMIC-IV + eICU-CRD) | 1,000 | 0.6588 | 0.6485 | 0.6530 | 0.6493 | 0.6533 | 0.0017 / 0.0110 / 0.0113 / 0.0113 | 64 |
| O2, NWICU (model from INSPIRE + eICU-CRD) | 250 | 0.6724 | 0.6806 | 0.6783 | 0.6767 | 0.6658 | 0.0064 / 0.0029 / 0.0037 / 0.0037 | 36 |
| O2, NWICU (model from INSPIRE + eICU-CRD) | 500 | 0.6712 | 0.6580 | 0.6617 | 0.6571 | 0.6565 | 0.0110 / 0.0168 / 0.0167 / 0.0170 | 32 |
| O2, NWICU (model from INSPIRE + eICU-CRD) | 1,000 | 0.6714 | 0.6452 | 0.6500 | 0.6460 | 0.6535 | 0.0028 / 0.0120 / 0.0272 / 0.0272 | 64 |
| O2, NWICU (model from INSPIRE + MIMIC-IV) | 250 | 0.6530 | 0.6726 | 0.6756 | 0.6723 | 0.6645 | 0.0004 / 0.0000 / 0.0004 / 0.0004 | 92 |
| O2, NWICU (model from INSPIRE + MIMIC-IV) | 500 | 0.6520 | 0.6577 | 0.6635 | 0.6595 | 0.6587 | 0.0016 / 0.0014 / 0.0015 / 0.0015 | 68 |
| O2, NWICU (model from INSPIRE + MIMIC-IV) | 1,000 | 0.6512 | 0.6454 | 0.6504 | 0.6484 | 0.6532 | 0.0045 / 0.0069 / 0.0068 / 0.0068 | 36 |

### S9. Semi-synthetic shift map: tables by target

Exploratory (decision log, 16-11-2026; results/exploratory/hypotension/shift_map_*.md). In each rotation target, a “true” risk p0 (a LightGBM retrained in the target, of the same family as the re-estimations) is distorted with a relation shift of intensity γ (log-odds per SD) and a non-monotone change of the link η, and outcomes are simulated from the distorted risk p*. Excess expected log-loss over p* (nats; mean over samples: 3, 3, 2 and 1 with 250, 1,000, 4,000 and all patients) on the test fold. Shown: logistic recalibration, the two re-estimations (update and from scratch), stacking, and the best of the eight options evaluated (intercept, logistic, isotonic, from scratch, update, two neighbour-based options analysed in a separate paper, Cayuela et al., 2026, and stacking, which combines the external logit with the vote of one of them). The two neighbour-based options alone were never the best; stacking was the best in some cells with 250 or 1,000 patients and no or a weak relation shift.

| **Target** | **η** | **γ** | **n** | **Logistic** | **Update** | **From scratch** | **Stacking** | **Best option** |
| --- | --- | --- | --- | --- | --- | --- | --- | --- |
| INSPIRE | 0.0 | 0.00 | 250 | 0.0109 | 0.0125 | 0.0162 | 0.0090 | stacking |
| INSPIRE | 0.0 | 0.00 | 1,000 | 0.0106 | 0.0087 | 0.0090 | 0.0074 | stacking |
| INSPIRE | 0.0 | 0.00 | 4,000 | 0.0106 | 0.0058 | 0.0050 | 0.0064 | from scratch |
| INSPIRE | 0.0 | 0.00 | all | 0.0105 | 0.0047 | 0.0036 | 0.0061 | from scratch |
| INSPIRE | 0.0 | 0.25 | 250 | 0.0094 | 0.0117 | 0.0169 | 0.0089 | stacking |
| INSPIRE | 0.0 | 0.25 | 1,000 | 0.0091 | 0.0084 | 0.0105 | 0.0080 | stacking |
| INSPIRE | 0.0 | 0.25 | 4,000 | 0.0090 | 0.0058 | 0.0057 | 0.0073 | from scratch |
| INSPIRE | 0.0 | 0.25 | all | 0.0090 | 0.0048 | 0.0043 | 0.0070 | from scratch |
| INSPIRE | 0.0 | 0.50 | 250 | 0.0140 | 0.0162 | 0.0219 | 0.0141 | logistic |
| INSPIRE | 0.0 | 0.50 | 1,000 | 0.0137 | 0.0103 | 0.0122 | 0.0133 | update |
| INSPIRE | 0.0 | 0.50 | 4,000 | 0.0136 | 0.0072 | 0.0072 | 0.0121 | update |
| INSPIRE | 0.0 | 0.50 | all | 0.0136 | 0.0059 | 0.0055 | 0.0114 | from scratch |
| INSPIRE | 0.0 | 1.00 | 250 | 0.0400 | 0.0278 | 0.0320 | 0.0404 | update |
| INSPIRE | 0.0 | 1.00 | 1,000 | 0.0399 | 0.0180 | 0.0193 | 0.0390 | update |
| INSPIRE | 0.0 | 1.00 | 4,000 | 0.0398 | 0.0117 | 0.0114 | 0.0307 | from scratch |
| INSPIRE | 0.0 | 1.00 | all | 0.0398 | 0.0091 | 0.0085 | 0.0272 | from scratch |
| INSPIRE | 0.3 | 0.00 | 250 | 0.0195 | 0.0166 | 0.0200 | 0.0160 | stacking |
| INSPIRE | 0.3 | 0.00 | 1,000 | 0.0193 | 0.0109 | 0.0110 | 0.0127 | update |
| INSPIRE | 0.3 | 0.00 | 4,000 | 0.0192 | 0.0073 | 0.0066 | 0.0103 | from scratch |
| INSPIRE | 0.3 | 0.00 | all | 0.0192 | 0.0061 | 0.0051 | 0.0097 | from scratch |
| INSPIRE | 0.3 | 0.25 | 250 | 0.0171 | 0.0155 | 0.0207 | 0.0149 | stacking |
| INSPIRE | 0.3 | 0.25 | 1,000 | 0.0167 | 0.0106 | 0.0125 | 0.0130 | update |
| INSPIRE | 0.3 | 0.25 | 4,000 | 0.0167 | 0.0077 | 0.0075 | 0.0112 | from scratch |
| INSPIRE | 0.3 | 0.25 | all | 0.0167 | 0.0063 | 0.0057 | 0.0107 | from scratch |
| INSPIRE | 0.3 | 0.50 | 250 | 0.0199 | 0.0180 | 0.0252 | 0.0194 | update |
| INSPIRE | 0.3 | 0.50 | 1,000 | 0.0198 | 0.0122 | 0.0145 | 0.0177 | update |
| INSPIRE | 0.3 | 0.50 | 4,000 | 0.0197 | 0.0088 | 0.0089 | 0.0152 | update |
| INSPIRE | 0.3 | 0.50 | all | 0.0197 | 0.0072 | 0.0068 | 0.0141 | from scratch |
| INSPIRE | 0.3 | 1.00 | 250 | 0.0422 | 0.0284 | 0.0340 | 0.0423 | update |
| INSPIRE | 0.3 | 1.00 | 1,000 | 0.0420 | 0.0185 | 0.0203 | 0.0403 | update |
| INSPIRE | 0.3 | 1.00 | 4,000 | 0.0419 | 0.0127 | 0.0123 | 0.0318 | from scratch |
| INSPIRE | 0.3 | 1.00 | all | 0.0418 | 0.0104 | 0.0097 | 0.0287 | from scratch |
| MIMIC-IV | 0.0 | 0.00 | 250 | 0.0105 | 0.0129 | 0.0194 | 0.0094 | stacking |
| MIMIC-IV | 0.0 | 0.00 | 1,000 | 0.0103 | 0.0082 | 0.0104 | 0.0078 | stacking |
| MIMIC-IV | 0.0 | 0.00 | 4,000 | 0.0103 | 0.0056 | 0.0055 | 0.0074 | from scratch |
| MIMIC-IV | 0.0 | 0.00 | all | 0.0102 | 0.0041 | 0.0031 | 0.0068 | from scratch |
| MIMIC-IV | 0.0 | 0.25 | 250 | 0.0208 | 0.0161 | 0.0220 | 0.0188 | update |
| MIMIC-IV | 0.0 | 0.25 | 1,000 | 0.0207 | 0.0097 | 0.0117 | 0.0152 | update |
| MIMIC-IV | 0.0 | 0.25 | 4,000 | 0.0206 | 0.0064 | 0.0065 | 0.0130 | update |
| MIMIC-IV | 0.0 | 0.25 | all | 0.0206 | 0.0046 | 0.0039 | 0.0113 | from scratch |
| MIMIC-IV | 0.0 | 0.50 | 250 | 0.0404 | 0.0213 | 0.0261 | 0.0357 | update |
| MIMIC-IV | 0.0 | 0.50 | 1,000 | 0.0401 | 0.0130 | 0.0145 | 0.0269 | update |
| MIMIC-IV | 0.0 | 0.50 | 4,000 | 0.0401 | 0.0085 | 0.0082 | 0.0221 | from scratch |
| MIMIC-IV | 0.0 | 0.50 | all | 0.0401 | 0.0060 | 0.0052 | 0.0184 | from scratch |
| MIMIC-IV | 0.0 | 1.00 | 250 | 0.0973 | 0.0353 | 0.0376 | 0.0807 | update |
| MIMIC-IV | 0.0 | 1.00 | 1,000 | 0.0966 | 0.0213 | 0.0211 | 0.0602 | from scratch |
| MIMIC-IV | 0.0 | 1.00 | 4,000 | 0.0965 | 0.0135 | 0.0126 | 0.0460 | from scratch |
| MIMIC-IV | 0.0 | 1.00 | all | 0.0965 | 0.0092 | 0.0081 | 0.0377 | from scratch |
| MIMIC-IV | 0.3 | 0.00 | 250 | 0.0139 | 0.0146 | 0.0202 | 0.0126 | stacking |
| MIMIC-IV | 0.3 | 0.00 | 1,000 | 0.0137 | 0.0096 | 0.0109 | 0.0106 | update |
| MIMIC-IV | 0.3 | 0.00 | 4,000 | 0.0136 | 0.0065 | 0.0061 | 0.0095 | from scratch |
| MIMIC-IV | 0.3 | 0.00 | all | 0.0136 | 0.0046 | 0.0037 | 0.0087 | from scratch |
| MIMIC-IV | 0.3 | 0.25 | 250 | 0.0235 | 0.0172 | 0.0225 | 0.0217 | update |
| MIMIC-IV | 0.3 | 0.25 | 1,000 | 0.0233 | 0.0109 | 0.0124 | 0.0177 | update |
| MIMIC-IV | 0.3 | 0.25 | 4,000 | 0.0233 | 0.0074 | 0.0071 | 0.0149 | from scratch |
| MIMIC-IV | 0.3 | 0.25 | all | 0.0232 | 0.0051 | 0.0043 | 0.0130 | from scratch |
| MIMIC-IV | 0.3 | 0.50 | 250 | 0.0418 | 0.0221 | 0.0267 | 0.0379 | update |
| MIMIC-IV | 0.3 | 0.50 | 1,000 | 0.0414 | 0.0141 | 0.0148 | 0.0288 | update |
| MIMIC-IV | 0.3 | 0.50 | 4,000 | 0.0413 | 0.0090 | 0.0086 | 0.0232 | from scratch |
| MIMIC-IV | 0.3 | 0.50 | all | 0.0413 | 0.0061 | 0.0054 | 0.0195 | from scratch |
| MIMIC-IV | 0.3 | 1.00 | 250 | 0.0952 | 0.0344 | 0.0370 | 0.0802 | update |
| MIMIC-IV | 0.3 | 1.00 | 1,000 | 0.0949 | 0.0213 | 0.0212 | 0.0606 | from scratch |
| MIMIC-IV | 0.3 | 1.00 | 4,000 | 0.0948 | 0.0138 | 0.0130 | 0.0461 | from scratch |
| MIMIC-IV | 0.3 | 1.00 | all | 0.0948 | 0.0094 | 0.0084 | 0.0376 | from scratch |
| eICU-CRD | 0.0 | 0.00 | 250 | 0.0067 | 0.0103 | 0.0162 | 0.0060 | stacking |
| eICU-CRD | 0.0 | 0.00 | 1,000 | 0.0065 | 0.0068 | 0.0093 | 0.0053 | stacking |
| eICU-CRD | 0.0 | 0.00 | 4,000 | 0.0065 | 0.0047 | 0.0048 | 0.0050 | update |
| eICU-CRD | 0.0 | 0.00 | all | 0.0065 | 0.0033 | 0.0025 | 0.0046 | from scratch |
| eICU-CRD | 0.0 | 0.25 | 250 | 0.0077 | 0.0112 | 0.0194 | 0.0078 | logistic |
| eICU-CRD | 0.0 | 0.25 | 1,000 | 0.0075 | 0.0076 | 0.0109 | 0.0074 | stacking |
| eICU-CRD | 0.0 | 0.25 | 4,000 | 0.0075 | 0.0051 | 0.0058 | 0.0069 | update |
| eICU-CRD | 0.0 | 0.25 | all | 0.0074 | 0.0035 | 0.0031 | 0.0061 | from scratch |
| eICU-CRD | 0.0 | 0.50 | 250 | 0.0164 | 0.0157 | 0.0232 | 0.0163 | update |
| eICU-CRD | 0.0 | 0.50 | 1,000 | 0.0162 | 0.0096 | 0.0128 | 0.0162 | update |
| eICU-CRD | 0.0 | 0.50 | 4,000 | 0.0161 | 0.0067 | 0.0071 | 0.0140 | update |
| eICU-CRD | 0.0 | 0.50 | all | 0.0161 | 0.0043 | 0.0038 | 0.0110 | from scratch |
| eICU-CRD | 0.0 | 1.00 | 250 | 0.0537 | 0.0262 | 0.0316 | 0.0525 | update |
| eICU-CRD | 0.0 | 1.00 | 1,000 | 0.0533 | 0.0168 | 0.0178 | 0.0496 | update |
| eICU-CRD | 0.0 | 1.00 | 4,000 | 0.0532 | 0.0104 | 0.0103 | 0.0332 | from scratch |
| eICU-CRD | 0.0 | 1.00 | all | 0.0531 | 0.0066 | 0.0059 | 0.0246 | from scratch |
| eICU-CRD | 0.3 | 0.00 | 250 | 0.0121 | 0.0130 | 0.0180 | 0.0103 | stacking |
| eICU-CRD | 0.3 | 0.00 | 1,000 | 0.0118 | 0.0079 | 0.0101 | 0.0087 | update |
| eICU-CRD | 0.3 | 0.00 | 4,000 | 0.0117 | 0.0057 | 0.0058 | 0.0078 | update |
| eICU-CRD | 0.3 | 0.00 | all | 0.0117 | 0.0039 | 0.0032 | 0.0071 | from scratch |
| eICU-CRD | 0.3 | 0.25 | 250 | 0.0122 | 0.0129 | 0.0196 | 0.0121 | stacking |
| eICU-CRD | 0.3 | 0.25 | 1,000 | 0.0118 | 0.0085 | 0.0116 | 0.0108 | update |
| eICU-CRD | 0.3 | 0.25 | 4,000 | 0.0118 | 0.0059 | 0.0064 | 0.0096 | update |
| eICU-CRD | 0.3 | 0.25 | all | 0.0118 | 0.0042 | 0.0037 | 0.0083 | from scratch |
| eICU-CRD | 0.3 | 0.50 | 250 | 0.0191 | 0.0163 | 0.0237 | 0.0191 | update |
| eICU-CRD | 0.3 | 0.50 | 1,000 | 0.0187 | 0.0111 | 0.0136 | 0.0182 | update |
| eICU-CRD | 0.3 | 0.50 | 4,000 | 0.0187 | 0.0074 | 0.0078 | 0.0156 | update |
| eICU-CRD | 0.3 | 0.50 | all | 0.0187 | 0.0049 | 0.0045 | 0.0125 | from scratch |
| eICU-CRD | 0.3 | 1.00 | 250 | 0.0522 | 0.0292 | 0.0346 | 0.0515 | update |
| eICU-CRD | 0.3 | 1.00 | 1,000 | 0.0517 | 0.0175 | 0.0187 | 0.0490 | update |
| eICU-CRD | 0.3 | 1.00 | 4,000 | 0.0516 | 0.0113 | 0.0109 | 0.0351 | from scratch |
| eICU-CRD | 0.3 | 1.00 | all | 0.0515 | 0.0069 | 0.0064 | 0.0260 | from scratch |

Because p0 belongs to the same family as the re-estimations, this map favours them; it shows where each option can win, not how often it does in real data.

### S10. Second confirmatory phase and sensitivity analyses

Pre-registered (OSF 10.17605/OSF.IO/SAJEX), except where marked exploratory (results/confirmatory_phase2/ and results/sensitivity/). Log-loss per landmark on held-out landmarks; samples of n local patients. “Wins” = lower log-loss; “beats” = wins in at least 80 % of samples. Best external option = the best of adopt, update and tuned update; best own option = the best of build, tuned build and logistic regression, both chosen on the test landmarks (upper bounds).

**S10.1 Hypotheses.**

- **G1** (building does not beat updating in H and T): 33 units (30 in H, 3 in T), no exception. Holds.
- **G2** (the diagnostic flags own-model wins): 3,280 samples of H, T and M; 931 flagged and 1,022 own-model wins. Risk difference 0.373 (unit-clustered bootstrap 95 % CI 0.228 to 0.506); sensitivity 0.53 (0.38 to 0.66), specificity 0.83 (0.75 to 0.89), positive predictive value 0.58 (0.44 to 0.70), negative 0.79 (0.73 to 0.86). Holds.
- **G3** (harmonization errors erode the external model’s advantage): stratified Cochran–Armitage trend z = 16.68 (one-sided p < 0.001); in M3 with 4,000 patients, building beats updating in 8 of 8 units. Holds. Share of samples in which the best own option wins, by unit and level (all sizes pooled):

| **Unit** | **M0** | **M1** | **M2** | **M3** |
| --- | --- | --- | --- | --- |
| Hypotension, INSPIRE | 10 % | 73 % | 90 % | 83 % |
| Hypotension, MIMIC-IV | 0 % | 63 % | 87 % | 80 % |
| Hypotension, eICU-CRD | 0 % | 23 % | 73 % | 63 % |
| O1, MIMIC-IV | 63 % | 97 % | 83 % | 100 % |
| O1, eICU-CRD | 57 % | 97 % | 93 % | 90 % |
| O2, INSPIRE | 50 % | 100 % | 97 % | 100 % |
| O2, MIMIC-IV | 13 % | 100 % | 100 % | 100 % |
| O2, eICU-CRD | 0 % | 93 % | 100 % | 100 % |
| **All 8 units (unit-clustered bootstrap 95 % CI)** | **24 %** (8 to 43 %) | **81 %** (61 to 95 %) | **90 %** (84 to 96 %) | **90 %** (80 to 98 %) |

- **G4** (cross-validation chooses at a bounded cost): 73 cells of T and M with at least 1,000 patients; median regret 0.00009 nats, 90th percentile 0.0011; no higher than that of closed testing in 90 % of cells. Holds.

**S10.2 Single hospitals (set H).** The 15 eICU-CRD hospitals with at least 600 patients (identifiers as in eICU-CRD), for hypotension and O2, with the external model already transported to eICU-CRD; the rest of each hospital’s patients is the test set. Mean difference in log-loss between the best own and the best external option, with the percentage of samples in which the own option wins (25 samples per size). In hospital h199 (603 patients) the 500-patient size could not be evaluated. Building never beat updating; the “update beats adopt from” column gives the break-even of updating against adopting.

| **Outcome** | **Hospital** | **Patients** | **Prevalence** | **Best own − best external: n = 100** | **n = 250** | **n = 500** | **Update beats adopt from** |
| --- | --- | --- | --- | --- | --- | --- | --- |
| Hypotension | h73 | 1,680 | 0.146 | +0.0171 (0 %) | +0.0070 (0 %) | +0.0048 (0 %) | never |
| Hypotension | h413 | 1,102 | 0.200 | +0.0179 (0 %) | +0.0082 (4 %) | +0.0040 (8 %) | never |
| Hypotension | h167 | 941 | 0.215 | +0.0194 (0 %) | +0.0124 (0 %) | +0.0068 (0 %) | never |
| Hypotension | h243 | 818 | 0.230 | +0.0171 (0 %) | +0.0096 (4 %) | +0.0059 (12 %) | 500 |
| Hypotension | h420 | 772 | 0.251 | +0.0204 (0 %) | +0.0118 (0 %) | +0.0067 (0 %) | never |
| Hypotension | h458 | 743 | 0.136 | +0.0158 (4 %) | +0.0108 (0 %) | +0.0062 (8 %) | never |
| Hypotension | h338 | 729 | 0.215 | +0.0204 (0 %) | +0.0103 (0 %) | +0.0062 (0 %) | never |
| Hypotension | h252 | 711 | 0.168 | +0.0134 (0 %) | +0.0090 (0 %) | +0.0042 (20 %) | never |
| Hypotension | h443 | 699 | 0.169 | +0.0144 (0 %) | +0.0073 (4 %) | +0.0053 (8 %) | never |
| Hypotension | h300 | 663 | 0.226 | +0.0168 (0 %) | +0.0091 (4 %) | +0.0053 (4 %) | never |
| Hypotension | h152 | 661 | 0.245 | +0.0211 (0 %) | +0.0107 (0 %) | +0.0066 (12 %) | never |
| Hypotension | h411 | 651 | 0.257 | +0.0229 (0 %) | +0.0113 (8 %) | +0.0048 (24 %) | never |
| Hypotension | h264 | 650 | 0.185 | +0.0203 (0 %) | +0.0133 (0 %) | +0.0082 (0 %) | never |
| Hypotension | h449 | 647 | 0.121 | +0.0215 (0 %) | +0.0113 (4 %) | +0.0063 (0 %) | never |
| Hypotension | h199 | 603 | 0.216 | +0.0161 (4 %) | +0.0069 (4 %) | not evaluated | never |
| O2 | h73 | 1,680 | 0.403 | +0.0319 (0 %) | +0.0139 (0 %) | +0.0082 (12 %) | 500 |
| O2 | h413 | 1,102 | 0.632 | +0.0162 (16 %) | −0.0010 (56 %) | −0.0017 (60 %) | 250 |
| O2 | h167 | 941 | 0.527 | +0.0196 (24 %) | +0.0052 (32 %) | 0.0000 (52 %) | 250 |
| O2 | h243 | 818 | 0.277 | +0.0049 (44 %) | −0.0031 (36 %) | −0.0012 (48 %) | 250 |
| O2 | h420 | 772 | 0.315 | +0.0333 (8 %) | +0.0202 (12 %) | +0.0153 (20 %) | 250 |
| O2 | h458 | 743 | 0.397 | +0.0220 (16 %) | +0.0014 (52 %) | +0.0019 (56 %) | 250 |
| O2 | h338 | 729 | 0.422 | +0.0389 (0 %) | +0.0204 (16 %) | +0.0138 (20 %) | 100 |
| O2 | h252 | 711 | 0.391 | +0.0379 (0 %) | +0.0136 (16 %) | +0.0079 (36 %) | never |
| O2 | h443 | 699 | 0.344 | +0.0393 (0 %) | +0.0151 (16 %) | +0.0136 (16 %) | never |
| O2 | h300 | 663 | 0.452 | +0.0289 (4 %) | +0.0133 (24 %) | +0.0080 (32 %) | 500 |
| O2 | h152 | 661 | 0.594 | +0.0003 (52 %) | −0.0031 (60 %) | +0.0034 (36 %) | 100 |
| O2 | h411 | 651 | 0.514 | +0.0191 (20 %) | +0.0023 (40 %) | +0.0026 (44 %) | 250 |
| O2 | h264 | 650 | 0.355 | +0.0265 (4 %) | +0.0128 (8 %) | +0.0042 (36 %) | never |
| O2 | h449 | 647 | 0.374 | +0.0160 (16 %) | −0.0009 (44 %) | +0.0032 (32 %) | 500 |
| O2 | h199 | 603 | 0.238 | +0.0038 (44 %) | +0.0024 (44 %) | not evaluated | never |

**S10.3 Time (set T).** MIMIC-IV, patients of 2008–2016 as local data and of 2017–2022 as test set.

| **Outcome** | **n** | **Adopt** | **Update** | **Build** | **Update, tuned** | **Build, tuned** | **Build, logistic** | **Best own − best external (wins)** | **Regret: CV / closed / v2** |
| --- | --- | --- | --- | --- | --- | --- | --- | --- | --- |
| Hypotension | 250 | 0.4823 | 0.4820 | 0.5020 | 0.4813 | 0.4969 | 0.5042 | +0.0160 (0 %) | 0.0007 / 0.0025 / 0.0007 |
| Hypotension | 500 | 0.4827 | 0.4804 | 0.4926 | 0.4808 | 0.4889 | 0.4969 | +0.0090 (0 %) | 0.0023 / 0.0020 / 0.0024 |
| Hypotension | 1,000 | 0.4824 | 0.4800 | 0.4881 | 0.4802 | 0.4864 | 0.4947 | +0.0065 (0 %) | 0.0012 / 0.0021 / 0.0024 |
| Hypotension | 2,000 | 0.4822 | 0.4789 | 0.4836 | 0.4797 | 0.4826 | 0.4905 | +0.0037 (0 %) | 0.0000 / 0.0020 / 0.0033 |
| Hypotension | 4,000 | 0.4829 | 0.4795 | 0.4820 | 0.4799 | 0.4818 | 0.4913 | +0.0022 (0 %) | 0.0000 / 0.0000 / 0.0000 |
| O1 | 250 | 0.0669 | 0.0691 | 0.0706 | 0.0689 | 0.0709 | 0.0706 | +0.0028 (0 %) | 0.0014 / 0.0041 / 0.0000 |
| O1 | 500 | 0.0670 | 0.0676 | 0.0700 | 0.0672 | 0.0694 | 0.0687 | +0.0019 (0 %) | 0.0012 / 0.0009 / 0.0002 |
| O1 | 1,000 | 0.0669 | 0.0682 | 0.0701 | 0.0676 | 0.0697 | 0.0684 | +0.0015 (0 %) | 0.0016 / 0.0006 / 0.0032 |
| O1 | 2,000 | 0.0666 | 0.0680 | 0.0684 | 0.0670 | 0.0679 | 0.0670 | +0.0005 (20 %) | 0.0014 / 0.0011 / 0.0018 |
| O1 | 4,000 | 0.0669 | 0.0674 | 0.0675 | 0.0671 | 0.0673 | 0.0671 | +0.0002 (40 %) | 0.0007 / 0.0006 / 0.0007 |
| O2 | 250 | 0.5875 | 0.5827 | 0.6079 | 0.5833 | 0.6000 | 0.6171 | +0.0193 (0 %) | 0.0043 / 0.0089 / 0.0057 |
| O2 | 500 | 0.5848 | 0.5789 | 0.5908 | 0.5762 | 0.5866 | 0.5974 | +0.0103 (0 %) | 0.0039 / 0.0101 / 0.0059 |
| O2 | 1,000 | 0.5856 | 0.5751 | 0.5863 | 0.5746 | 0.5846 | 0.5957 | +0.0103 (0 %) | 0.0007 / 0.0102 / 0.0105 |
| O2 | 2,000 | 0.5850 | 0.5685 | 0.5752 | 0.5681 | 0.5769 | 0.5906 | +0.0070 (0 %) | 0.0012 / 0.0081 / 0.0165 |
| O2 | 4,000 | 0.5854 | 0.5646 | 0.5695 | 0.5646 | 0.5702 | 0.5894 | +0.0053 (0 %) | 0.0000 / 0.0000 / 0.0000 |

**S10.4 Harmonization errors (set M).** The 8 rotation units at the four cumulative levels (M0, none; M1, units; M2, definitions and unrecorded inputs; M3, coding); the errors affect only what the external model receives. Break-even of building against updating; mean best own − best external difference with the percentage of own wins (10 samples per size); and the percentage of samples flagged by the diagnostic.

| **Unit** | **Level** | **Build beats update from** | **Best own − best external: n = 250** | **n = 1,000** | **n = 4,000** | **Flagged samples (250 / 1,000 / 4,000)** |
| --- | --- | --- | --- | --- | --- | --- |
| Hypotension, INSPIRE | M0 | never | +0.0077 (0 %) | +0.0015 (10 %) | +0.0006 (20 %) | 30 % / 0 % / 0 % |
| Hypotension, INSPIRE | M1 | 4,000 | +0.0008 (40 %) | −0.0008 (90 %) | −0.0010 (90 %) | 0 % / 0 % / 0 % |
| Hypotension, INSPIRE | M2 | 250 | −0.0013 (70 %) | −0.0025 (100 %) | −0.0016 (100 %) | 0 % / 0 % / 0 % |
| Hypotension, INSPIRE | M3 | 1,000 | −0.0005 (60 %) | −0.0015 (90 %) | −0.0016 (100 %) | 0 % / 0 % / 0 % |
| Hypotension, MIMIC-IV | M0 | never | +0.0112 (0 %) | +0.0041 (0 %) | +0.0012 (0 %) | 0 % / 0 % / 0 % |
| Hypotension, MIMIC-IV | M1 | 1,000 | +0.0008 (20 %) | −0.0010 (70 %) | −0.0019 (100 %) | 0 % / 0 % / 0 % |
| Hypotension, MIMIC-IV | M2 | 1,000 | +0.0004 (60 %) | −0.0015 (100 %) | −0.0019 (100 %) | 0 % / 0 % / 0 % |
| Hypotension, MIMIC-IV | M3 | 1,000 | −0.0001 (40 %) | −0.0017 (100 %) | −0.0022 (100 %) | 0 % / 0 % / 0 % |
| Hypotension, eICU-CRD | M0 | never | +0.0110 (0 %) | +0.0039 (0 %) | +0.0017 (0 %) | 10 % / 0 % / 0 % |
| Hypotension, eICU-CRD | M1 | never | +0.0039 (0 %) | +0.0015 (0 %) | −0.0002 (70 %) | 0 % / 0 % / 0 % |
| Hypotension, eICU-CRD | M2 | 4,000 | +0.0016 (30 %) | −0.0011 (90 %) | −0.0012 (100 %) | 10 % / 0 % / 0 % |
| Hypotension, eICU-CRD | M3 | 4,000 | +0.0022 (20 %) | −0.0005 (70 %) | −0.0010 (100 %) | 0 % / 0 % / 0 % |
| O1, MIMIC-IV | M0 | never | +0.0006 (30 %) | −0.0005 (80 %) | −0.0006 (80 %) | 100 % / 100 % / 100 % |
| O1, MIMIC-IV | M1 | 4,000 | −0.0023 (90 %) | −0.0022 (100 %) | −0.0013 (100 %) | 100 % / 100 % / 100 % |
| O1, MIMIC-IV | M2 | never | −0.0004 (60 %) | −0.0010 (90 %) | −0.0007 (100 %) | 100 % / 100 % / 100 % |
| O1, MIMIC-IV | M3 | 4,000 | −0.0025 (100 %) | −0.0020 (100 %) | −0.0010 (100 %) | 100 % / 100 % / 100 % |
| O1, eICU-CRD | M0 | 4,000 | +0.0006 (40 %) | −0.0001 (50 %) | −0.0004 (80 %) | 0 % / 0 % / 0 % |
| O1, eICU-CRD | M1 | 250 | −0.0034 (100 %) | −0.0021 (90 %) | −0.0023 (100 %) | 60 % / 80 % / 80 % |
| O1, eICU-CRD | M2 | 1,000 | −0.0029 (90 %) | −0.0020 (90 %) | −0.0016 (100 %) | 90 % / 100 % / 100 % |
| O1, eICU-CRD | M3 | 4,000 | −0.0028 (80 %) | −0.0020 (90 %) | −0.0015 (100 %) | 90 % / 100 % / 100 % |
| O2, INSPIRE | M0 | 4,000 | +0.0035 (30 %) | +0.0013 (40 %) | −0.0019 (80 %) | 80 % / 60 % / 100 % |
| O2, INSPIRE | M1 | 250 | −0.0187 (100 %) | −0.0073 (100 %) | −0.0048 (100 %) | 100 % / 100 % / 100 % |
| O2, INSPIRE | M2 | 250 | −0.0214 (100 %) | −0.0102 (100 %) | −0.0047 (90 %) | 100 % / 100 % / 100 % |
| O2, INSPIRE | M3 | 250 | −0.0244 (100 %) | −0.0099 (100 %) | −0.0053 (100 %) | 100 % / 100 % / 100 % |
| O2, MIMIC-IV | M0 | never | +0.0178 (0 %) | +0.0068 (0 %) | +0.0009 (40 %) | 20 % / 0 % / 0 % |
| O2, MIMIC-IV | M1 | 250 | −0.0119 (100 %) | −0.0063 (100 %) | −0.0048 (100 %) | 90 % / 100 % / 100 % |
| O2, MIMIC-IV | M2 | 250 | −0.0247 (100 %) | −0.0106 (100 %) | −0.0057 (100 %) | 100 % / 100 % / 100 % |
| O2, MIMIC-IV | M3 | 250 | −0.0205 (100 %) | −0.0093 (100 %) | −0.0050 (100 %) | 100 % / 100 % / 100 % |
| O2, eICU-CRD | M0 | never | +0.0178 (0 %) | +0.0060 (0 %) | +0.0015 (0 %) | 50 % / 10 % / 0 % |
| O2, eICU-CRD | M1 | 250 | −0.0046 (80 %) | −0.0047 (100 %) | −0.0042 (100 %) | 90 % / 100 % / 100 % |
| O2, eICU-CRD | M2 | 250 | −0.0148 (100 %) | −0.0067 (100 %) | −0.0045 (100 %) | 100 % / 100 % / 100 % |
| O2, eICU-CRD | M3 | 250 | −0.0157 (100 %) | −0.0060 (100 %) | −0.0033 (100 %) | 100 % / 100 % / 100 % |

**S10.5 Diagnostic accuracy by scenario and wins with a minimum margin (exploratory).** Same estimator as G2 within each scenario (Table 4 of the article), and a re-reading of the second-phase samples, without refitting models, that only counts an own-model win when its log-loss advantage exceeds the margin. Margin 0 reproduces the registered figures.

| **Scenario** | **Units** | **Margin (nats)** | **Risk difference (95 % CI)** | **Own wins** | **PPV** | **NPV** |
| --- | --- | --- | --- | --- | --- | --- |
| H, single hospitals | 30 | 0.0 | 0.074 (−0.059 to 0.177) | 15 % | 0.21 | 0.86 |
| H, single hospitals | 30 | 0.001 | 0.079 (−0.043 to 0.174) | 14 % | 0.20 | 0.88 |
| H, single hospitals | 30 | 0.002 | 0.079 (−0.030 to 0.165) | 12 % | 0.18 | 0.90 |
| T, time | 3 | 0.0 | 0.073 (0.000 to 0.077) | 2 % | 0.07 | 1.00 |
| T, time | 3 | 0.001 | 0.000 (0.000 to 0.000) | 0 % | 0.00 | 1.00 |
| T, time | 3 | 0.002 | 0.000 (0.000 to 0.000) | 0 % | 0.00 | 1.00 |
| M0, no error | 8 | 0.0 | 0.315 (−0.192 to 0.498) | 24 % | 0.47 | 0.84 |
| M0, no error | 8 | 0.001 | 0.158 (−0.080 to 0.261) | 11 % | 0.23 | 0.93 |
| M0, no error | 8 | 0.002 | 0.115 (−0.009 to 0.250) | 4 % | 0.12 | 0.99 |
| M1 to M3, with errors | 24 | 0.0 | 0.241 (0.132 to 0.379) | 87 % | 0.96 | 0.28 |
| M1 to M3, with errors | 24 | 0.001 | 0.358 (0.182 to 0.542) | 73 % | 0.87 | 0.49 |
| M1 to M3, with errors | 24 | 0.002 | 0.471 (0.255 to 0.667) | 55 % | 0.73 | 0.74 |
| H, T and M0, no induced error | 41 | 0.0 | 0.100 (−0.010 to 0.200) | 16 % | 0.24 | 0.86 |
| H, T and M0, no induced error | 41 | 0.001 | 0.075 (−0.022 to 0.160) | 13 % | 0.19 | 0.89 |
| H, T and M0, no induced error | 41 | 0.002 | 0.068 (−0.023 to 0.147) | 10 % | 0.16 | 0.91 |
| H, T and M (registered pool, G2) | 65 | 0.0 | 0.373 (0.228 to 0.506) | 31 % | 0.58 | 0.79 |
| H, T and M (registered pool, G2) | 65 | 0.001 | 0.349 (0.214 to 0.477) | 26 % | 0.51 | 0.84 |
| H, T and M (registered pool, G2) | 65 | 0.002 | 0.318 (0.191 to 0.445) | 20 % | 0.43 | 0.89 |

**S10.6 Balanced options in NWICU and T2 (exploratory).** Specified in the decision log before being run. The 7 NWICU units with the balanced options of the second phase (iterations by inner 3-fold patient-grouped cross-validation, refit on all n patients; tuned update), 10 samples per size:

| **NWICU unit** | **n** | **Build − update (build wins)** | **Update − adopt (update wins)** | **Best own − best external (own wins)** |
| --- | --- | --- | --- | --- |
| Hypotension (model from MIMIC-IV + eICU-CRD) | 250 | +0.0093 (0 %) | +0.0060 (0 %) | +0.0106 (0 %) |
| Hypotension (model from MIMIC-IV + eICU-CRD) | 500 | +0.0058 (10 %) | +0.0035 (0 %) | +0.0065 (0 %) |
| Hypotension (model from MIMIC-IV + eICU-CRD) | 1,000 | +0.0039 (20 %) | +0.0019 (20 %) | +0.0031 (20 %) |
| Hypotension (model from INSPIRE + eICU-CRD) | 250 | +0.0108 (0 %) | +0.0038 (10 %) | +0.0105 (0 %) |
| Hypotension (model from INSPIRE + eICU-CRD) | 500 | +0.0073 (0 %) | +0.0012 (30 %) | +0.0050 (0 %) |
| Hypotension (model from INSPIRE + eICU-CRD) | 1,000 | +0.0043 (10 %) | +0.0008 (30 %) | +0.0031 (0 %) |
| Hypotension (model from INSPIRE + MIMIC-IV) | 250 | +0.0075 (10 %) | +0.0070 (0 %) | +0.0100 (0 %) |
| Hypotension (model from INSPIRE + MIMIC-IV) | 500 | +0.0056 (10 %) | +0.0033 (10 %) | +0.0048 (0 %) |
| Hypotension (model from INSPIRE + MIMIC-IV) | 1,000 | +0.0034 (0 %) | +0.0008 (30 %) | +0.0022 (10 %) |
| O1 (model from MIMIC-IV + eICU-CRD) | 250 | +0.0064 (0 %) | −0.0009 (70 %) | +0.0043 (10 %) |
| O1 (model from MIMIC-IV + eICU-CRD) | 500 | +0.0035 (10 %) | −0.0020 (80 %) | +0.0021 (10 %) |
| O1 (model from MIMIC-IV + eICU-CRD) | 1,000 | +0.0035 (10 %) | −0.0026 (80 %) | +0.0015 (20 %) |
| O2 (model from MIMIC-IV + eICU-CRD) | 250 | −0.0028 (70 %) | +0.0127 (20 %) | +0.0075 (10 %) |
| O2 (model from MIMIC-IV + eICU-CRD) | 500 | +0.0059 (30 %) | −0.0094 (90 %) | +0.0092 (0 %) |
| O2 (model from MIMIC-IV + eICU-CRD) | 1,000 | +0.0051 (20 %) | −0.0154 (100 %) | +0.0071 (0 %) |
| O2 (model from INSPIRE + eICU-CRD) | 250 | +0.0015 (60 %) | −0.0020 (70 %) | +0.0068 (20 %) |
| O2 (model from INSPIRE + eICU-CRD) | 500 | +0.0059 (30 %) | −0.0163 (100 %) | +0.0076 (10 %) |
| O2 (model from INSPIRE + eICU-CRD) | 1,000 | +0.0067 (10 %) | −0.0291 (100 %) | +0.0070 (0 %) |
| O2 (model from INSPIRE + MIMIC-IV) | 250 | +0.0036 (40 %) | +0.0168 (0 %) | +0.0131 (20 %) |
| O2 (model from INSPIRE + MIMIC-IV) | 500 | +0.0065 (30 %) | +0.0004 (40 %) | +0.0078 (0 %) |
| O2 (model from INSPIRE + MIMIC-IV) | 1,000 | +0.0063 (20 %) | −0.0105 (90 %) | +0.0075 (0 %) |

T2 with balanced options (5 samples up to 2,000 patients and 3 above; fixed test set):

| **Target** | **n** | **Adopt** | **Update** | **Build** | **Build − update (build wins)** |
| --- | --- | --- | --- | --- | --- |
| MIMIC-IV | 250 | 1.0965 | 1.1195 | 1.1308 | +0.0113 (0 %) |
| MIMIC-IV | 500 | 1.0942 | 1.0812 | 1.0813 | 0.0000 (60 %) |
| MIMIC-IV | 1,000 | 1.0923 | 1.0671 | 1.0514 | −0.0158 (100 %) |
| MIMIC-IV | 2,000 | 1.0921 | 1.0491 | 1.0315 | −0.0176 (100 %) |
| MIMIC-IV | 4,000 | 1.0919 | 1.0333 | 1.0176 | −0.0157 (100 %) |
| MIMIC-IV | 8,000 | 1.0918 | 1.0117 | 0.9983 | −0.0134 (100 %) |
| eICU-CRD | 250 | 1.1103 | 1.1336 | 1.1149 | −0.0187 (100 %) |
| eICU-CRD | 500 | 1.1099 | 1.1231 | 1.0982 | −0.0249 (80 %) |
| eICU-CRD | 1,000 | 1.1048 | 1.0829 | 1.0656 | −0.0173 (100 %) |
| eICU-CRD | 2,000 | 1.1034 | 1.0629 | 1.0474 | −0.0155 (100 %) |
| eICU-CRD | 4,000 | 1.1034 | 1.0436 | 1.0318 | −0.0117 (100 %) |
| eICU-CRD | 8,000 | 1.1036 | 1.0269 | 1.0223 | −0.0047 (100 %) |

With balanced options, building beat updating in 4 of the 17 units of the first part: the two T2 targets (from 1,000 patients in MIMIC-IV and from 250 in eICU-CRD) and, with 4,000 patients, O1 in eICU-CRD and O2 in INSPIRE (set M, level M0; S10.4), by 0.0003 and 0.002 nats.
